# Distinct Lexical-Semantic and Spoken-Fluency Dimensions of Cognitive Performance

**DOI:** 10.64898/2026.12.24.26371447

**Authors:** David L. Woods, Oscar Kronenberger, Kathleen Hall, Isabella Jaramillo, Mike Blank, Kristin Geraci, Peter Pebler, David K. Johnson

## Abstract

**Background:** Automated speech and language measures (SLMs) extracted during cognitive testing correlate with conventional cognitive test scores. However, it remains unclear whether SLMs capture additional dimensions of cognitive performance. We investigated whether lexical-semantic production (LS) and temporal spoken fluency (SF) represent distinguishable cognitive factors when modeled alongside conventional cognitive measures.

**Methods:** We tested 2,157 healthy community-dwelling adults aged 18–89 years using 18 tests of the California Cognitive Assessment Battery (CCAB), which generated 33 SLMs from four discursive speech samples and two read-aloud tasks, as well as 59 more conventional performance measures. Measures were grouped into multitask parcels representing verbal executive function (EF), processing speed (PS), episodic memory (EM), LS, and SF. Domain assignments were evaluated using exploratory graph analysis. Bifactor-(S-1) confirmatory factor models were fitted to raw and demographically adjusted scores. Restricted models tested whether LS and SF could be combined, merged with conventional domains, or eliminated as separate factors. Robustness was evaluated using alternative reference domains, invariance analyses, and an expanded battery that added 15 SLM and 25 non-SLM measures from nine additional tests in 1,035 participants.

**Results:** The primary five-domain bifactor-(S-1) model, with EF as the reference domain, fit well before and after comprehensive demographic residualization (robust CFI = 0.990 and 0.991; RMSEA = 0.052 and 0.041, respectively). LS and SF showed substantial specific-factor loadings in raw scores (0.78 and 0.66–0.68, respectively), which increased after residualization (0.85–0.86 and 0.71–0.72). Combining LS and SF into a single speech factor, merging LS with EM or SF with PS, or eliminating either or both speech-specific factors substantially worsened model fit (ΔBIC ≥ +776). LS was associated with vocabulary, whereas SF was more strongly associated with processing speed. The LS–SF distinction persisted across models with EM and PS reference domains and in task-adjusted multitrait–multimethod analyses. With comprehensive demographic adjustment, conventional cognitive factors, including the EF-referenced general factor and PS and EM specific factors, accounted for only 20% of the model-estimated common variance of LS and 33% of SF.

**Conclusions:** Quantifying speech and language performance during cognitive testing reveals distinguishable dimensions of cognitive performance that are inadequately represented by the conventional cognitive domains examined here or by a unitary speech factor. Separately scoring LS and SF preserves psychometrically distinct information and provides insight into the complex cognitive operations underlying discursive speech.

**Highlights:**

- We tested 2,157 healthy community-dwelling adults aged 18–89 years using 18 tests of the California Cognitive Assessment Battery (CCAB), which generated 33 speech and language measures (SLMs) from four discursive speech samples and two read-aloud tasks, and 59 conventional performance measures.
- Measures were grouped into multitask parcels representing two SLM domains, lexical-semantic production (LS) and temporal spoken fluency (SF), and three conventional domains, executive function (EF), processing speed (PS), and episodic memory (EM), and were modeled with confirmatory factor analysis.
- Distinct SLM domains were required for satisfactory solutions. Merging LS and SF, combining them with conventional domains, or eliminating either or both factors substantially worsened model fit.
- The LS–SF distinction persisted across demographic adjustments, alternative models, task-level validation, and expanded assessments.
- After demographic adjustment, conventional cognitive factors accounted for only 20% of model-estimated common variance in LS and 33% in SF.

## INTRODUCTION

Speech and language measures (SLMs), including measures of narrative content, word production, speech rate, and pausing, correlate with cognitive-test performance (Alexopoulou et al., 2025; Chen et al., 2026) and with clinical and biological indicators of neurodegenerative disease (Berthier et al., 2026; Ding et al., 2024; He et al., 2025; Heitz et al., 2026; Ikeuchi et al., 2026; König et al., 2026; Mueller, Hermann, et al., 2018; Skirrow et al., 2024).

Factor analyses of SLMs have distinguished semantic, syntactic, informational, and acoustic dimensions (Fraser et al., 2016), and individual SLMs have shown different associations with conventional cognitive abilities. In a systematic review of 22 studies involving 747 older adults, Manderson et al. (2025) found associations between articulation rate and processing speed, attention, and executive function. More recently, Heitz et al. (2026) found that an SLM composite from multiple tasks predicted a language composite from conventional tests (verbal fluency and Boston Naming Test, R^2^ = 0.27) more accurately than executive function (0.13), psychomotor speed (0.05), or verbal memory (0.04) composites.

Most investigations have treated speech measures as predictors of conventional cognitive performance scores or have analyzed speech-domain structure separately. Although these findings establish relationships between SLMs and conventional cognitive abilities, they do not establish whether SLMs capture cognitive factors that are not represented in conventional factor analyses.

The present study used confirmatory factor analysis to elucidate the cognitive domain structure of the California Cognitive Assessment Battery (CCAB) (Woods et al., 2024), a 2-hr cognitive assessment that included 18 selected subtests. We extracted 33 SLMs from recordings of four discursive speech samples and two read-aloud tasks, along with 59 measures from other tests. Based on psycholinguistic distinctions between word selection/message organization and temporal and articulatory speech production (Dell, 1986; Levelt, 1989), we evaluated two candidate SLM domains: lexical-semantic production (LS), reflecting the quantity and semantic content of spoken language, and temporal spoken fluency (SF), reflecting the timing and efficiency of speech output. We tested whether LS and SF were distinguished from each other and from conventional factors of verbal executive function (EF), episodic memory (EM), and processing speed (PS), or whether conventional factors alone or a unitary speech factor could adequately represent the observed covariance.

## METHODS

### Analytical approach

We fitted multiple bifactor-(S-1) confirmatory factor models (Eid et al., 2017) to scores from 2,157 participants. The primary model used verbal executive function (EF), estimated from category-fluency tasks, as the reference domain. Models were fitted to raw scores, scores adjusted for age, education, and gender (AEG), and scores comprehensively corrected for a larger set of demographic and racial/ethnic predictors (Woods, Hall, et al., 2026). Restricted-model comparisons tested whether LS and SF could be merged, individually combined with conventional domains, or eliminated as specific factors. We examined associations with conventional domains and vocabulary. Robustness analyses evaluated PS and EM reference domains, a symmetrical bifactor model, the objectivity of parcel construction, metric and scalar invariance in demographic subgroups, and generalization to an expanded measurement battery.

### Participants and assessments

The sample comprised 2,157 community-dwelling, racially and ethnically diverse, English-proficient adults aged 18–89 years who completed the CCAB (19 participants were excluded for excessive missing scores; limited missing scores in the remaining participants were imputed, as described below). Participants reported no neurological or psychiatric diagnoses and had adequate vision and hearing for at-home assessment.

Participant characteristics are summarized in Table 1. The earlier enrollment cohort (Group 1, n = 1,038) was older on average than the later cohort (Group 2, n = 1,119). Most Group 1 participants (1,035) underwent expanded testing on a preceding day. All participants provided written informed consent under WCG Institutional Review Board protocol 20201196.

**Table 1.** Demographic characteristics of the full sample and enrollment groups. The expanded 2-day battery was completed by 1,035 of 1,038 Group 1 participants; Group 2 completed the core battery. Race/ethnicity categories are mutually exclusive.

| **Characteristic** | **Full sample (n=2,157)** | **Group 1: earlier cohorts, with 2-day tests (n=1,038)** | **Group 2: single-day, without 2-day tests (n=1,119)** |
|---|---|---|---|
| Age, M (SD) | 52.0 (17.4) | 62.3 (13.8) | 42.4 (14.7) |
| Age range (years) | 18–89 | 18–89 | 18–87 |
| Education, years, M (SD) | 15.5 (2.9) | 15.9 (3.0) | 15.1 (2.7) |
| Female, n (%) | 1,234 (57.2%) | 582 (56.1%) | 652 (58.3%) |
| Race/Ethnicity, n (%) |  |  |  |
| White (non-Hispanic) | 705 (32.7%) | 329 (31.7%) | 376 (33.6%) |
| Black/African American (non-Hispanic) | 467 (21.7%) | 281 (27.1%) | 186 (16.6%) |
| Asian (non-Hispanic) | 386 (17.9%) | 189 (18.2%) | 197 (17.6%) |
| Hispanic/Latino (any race) | 363 (16.8%) | 153 (14.7%) | 210 (18.8%) |
| Other / Multiracial (non-Hispanic) | 236 (10.9%) | 86 (8.3%) | 150 (13.4%) |

The CCAB was administered in participants’ homes using tablet computers with telemedical proctoring (Woods et al., 2024). Eighteen core tests generated 33 SLMs and 59 non-SLM measures spanning accuracy, response timing, response organization, and kinematics. Four discursive speech samples (immediate and delayed recall in a story-recall task and a picture-description task) and two read-aloud tasks were transcribed and timestamped with consensus automated speech recognition (Woods et al., 2025), followed by SLM extraction. Additional tests, administered on the preceding day to 1,035 Group 1 participants, generated 15 additional SLMs from a different story-recall task and 25 additional non-SLM measures. Vocabulary scores (Woods, Blank, et al., 2026) were included in demographic correction and auxiliary analyses but not in CFA parcels.

### Scores and parcel construction

Scores were oriented so that higher values indicated better performance. Temporal variables were log-transformed and sign-adjusted; all indicators were winsorized and standardized. Nineteen participants with more than 25% missing scores (<1% of the sample) were excluded. Remaining missing values (<2% of scores) were imputed using missRanger (Mayer, 2019).

Individual measures were assigned to five theory-guided domains. Two SLM domains quantified discursive speech content and spoken-response timing: LS (word output, lexical statistics, narrative keywords, and n-gram overlap) and SF (speech rate, articulation rate, pausing, and interword intervals, along with response efficiency in tasks requiring brief spoken responses). Individual SLMs showed same-form test–retest correlations ranging from 0.38 to 0.82 at next-day retest (n = 930 for story recall; n = 99–100 for picture description and list reading; Supplementary Methods). To reduce redundancy, only one measure was included in domain averages among closely related measures with high intercorrelations (r > 0.80, e.g., type-token ratio, Brunet’s index, and Honoré’s statistic). The three conventional domains were verbal EF (primarily category-fluency measures and Semantic Stroop accuracy), PS (speed and efficiency of non-speech responses), and EM (verbal learning, recall, short-term retention accuracy, figure drawing recall, and digit span). Complete score-to-parcel mapping is provided in Supplementary Table S1.

Each of the five domains included 11–25 measures (18–32 in the expanded battery) divided into two balanced, multitask parcels per domain (ten parcels in total). Measures from the same task were assigned to the same multitask parcel, except where necessary to achieve parcel balance. Parcel scores were averages of standardized measures. For the non-reference specific factors, the two unstandardized parcel loadings were constrained equal to stabilize estimation. Parcel sensitivity to measure assignment was evaluated in the primary model with 100 random balanced assignments. Two additional analyses reassigned recall-accuracy scores from LS to EM or weighted tests equally within parcels irrespective of how many measures they contributed (Supplementary Methods).

### Demographic adjustment

Raw parcels were compared with parcels residualized with age, education, and gender (AEG) and with the CCAB comprehensive demographic model (CCM+) that additionally included age squared, vocabulary, childhood English exposure, computer use, daily medication use, and race/ethnicity. CCM+ predictors were selected separately for each parcel using repeated LASSO stability selection and refitted by ordinary least squares. Residualized parcels were rescaled to unit variance. Predictors and selection procedures are detailed in the Supplementary Methods and Woods, Hall, et al. (2026). CCM+ correction reduced covariance associated with demographic predictors, including vocabulary. Additional analyses residualized raw parcels for vocabulary alone or for CCM+ predictors excluding vocabulary to clarify the influence of vocabulary on factor structure.

### Confirmatory factor models and reference domains

Models were estimated using robust maximum likelihood (MLR), Huber–White standard errors, and scaled fit statistics for non-normal indicators (Rosseel, 2012; Satorra & Bentler, 2001). In the primary bifactor-(S-1) model (Eid et al., 2017), EF parcels, composed primarily of category-fluency measures, loaded only on the general reference factor, denoted g for brevity. PS, EM, LS, and SF parcels loaded on g and their respective specific factors, with the specific factors orthogonal to g but permitted to correlate with each other. Two alternative S-1 models used PS or EM as the reference domain. Finally, a symmetrical bifactor model was evaluated that included all five domains as specific factors. Fit was evaluated using robust CFI, RMSEA, and SRMR.

### Domain assignment validation

To evaluate theory-guided domain assignments independently of parcel construction, exploratory graph analysis (EGA) (Christensen & Golino, 2021; Golino & Demetriou, 2017) identified communities among the 92 individual measures without reference to the predefined domains. Data-derived communities were then compared with domain assignments.

### Comparisons, auxiliary analyses, and validation

Six restricted models assessed whether LS and SF were distinguishable: three combined LS with EM, SF with PS, or LS with SF, and three removed LS, SF, or both as specific factors, leaving their parcels to load only on g. All comparisons retained the same parcels and reference definition. Models were compared using robust fit indices, BIC differences, and scaled-shifted likelihood-ratio difference tests for nested restrictions (Satorra, 2000). Additional analyses used PS or EM as S-1 reference domains, along with a symmetrical bifactor model (Supplementary Tables S8 and S17). Differences between correlations of conventional factors with LS and SF were evaluated using Wald tests of latent covariances (latent variances fixed at 1), with delta-method confidence intervals (Table 3; Supplementary Table S16).

**Table 2.** Restricted-model comparisons using CCM+-adjusted parcels (n = 2,157). Positive ΔBIC favors the full model; all scaled-shifted likelihood-ratio tests: p < .001.

| **Model (residualized)** | **Robust CFI** | **Robust RMSEA** | **ΔBIC** | **Scaled-shifted Δχ<sup>2</sup> (df)** |
|---|---|---|---|---|
| Full: g + PS, LS, EM, SF | 0.991 | 0.041 | — | — |
| LS + SF merged | 0.895 | 0.130 | +914 | 841 (3) |
| LS + EM merged | 0.897 | 0.130 | +904 | 800 (3) |
| SF + PS merged | 0.910 | 0.121 | +776 | 642 (3) |
| No LS specific factor | 0.846 | 0.156 | +1,398 | 1,031 (4) |
| No SF specific factor | 0.882 | 0.136 | +1,017 | 840 (4) |
| No LS or SF specific factors | 0.726 | 0.197 | +2,550 | 2,043 (7) |

**Table 3.**
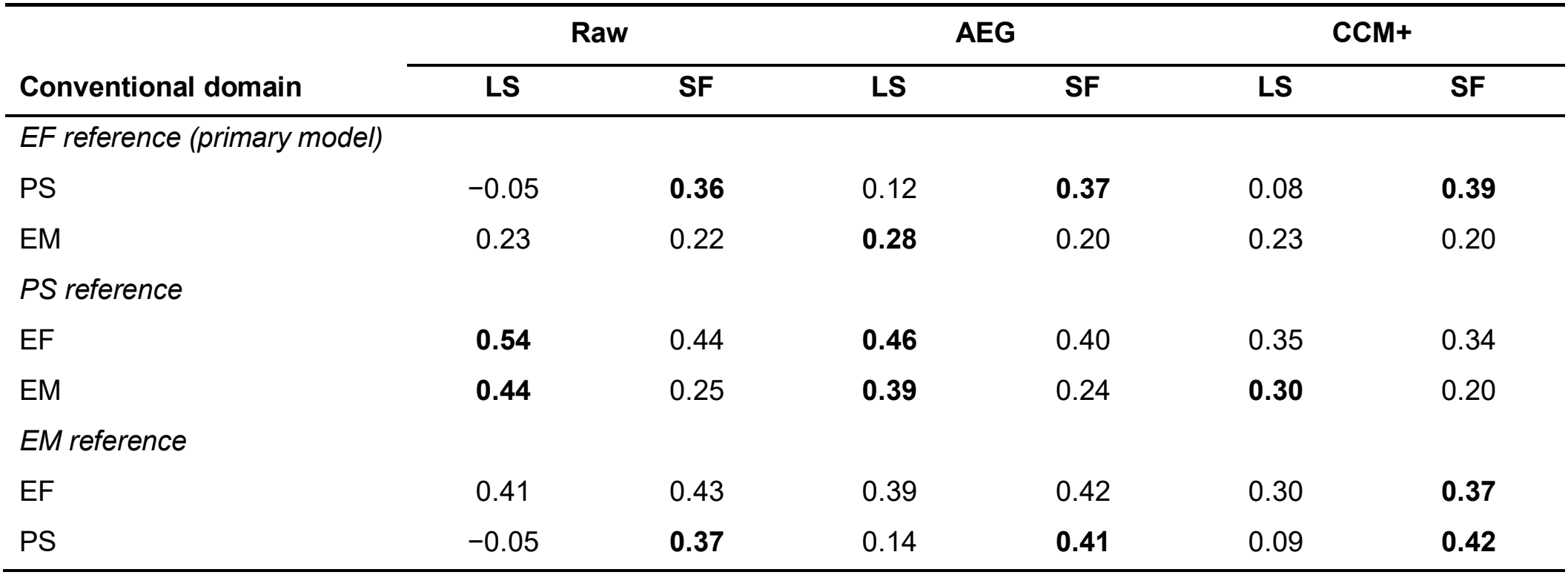
Standardized correlations of conventional domains with LS and SF specific factors under EF-, PS-, and EM-referenced S-1 models (n = 2,157). Bold values indicate statistically larger pairwise correlations (Wald tests, p < .05). AEG = age, education, gender correction; CCM+ = comprehensive demographic correction. Detailed tests are given in Supplementary Table S16.

The proportion of model-estimated common variance in the LS and SF parcels accounted for by conventional cognitive factors was calculated as (λg^2^ + λs^2^R^2^)/(λg^2^ + λs^2^), where λg and λs are standardized general- and specific-factor loadings, respectively, and R^2^ is the proportion of variance in the LS or SF specific factor jointly explained by non-SLM factors. Thus, in the primary model, the numerator includes variance attributable to the EF-referenced general factor (*g*) and additional variance associated with PS and EM.

To distinguish discursive speech timing from brief-response efficiency that also contributed to SF, SF was partitioned into 12 discursive measures and eight brief-response efficiency measures, with two parcels for each subgroup in a 12-parcel model (Supplementary Methods). Vocabulary (raw scores) was also regressed on the factors as an auxiliary outcome.

Multi-group CFA evaluated configural, metric, and scalar invariance across enrollment cohorts and demographic strata, using practical criteria of ΔCFI ≥ −0.010 and ΔRMSEA ≤ +0.015 (Chen, 2007). The expanded battery was analyzed in 1,035 participants, and cross-task/domain analyses and a multitrait–multimethod model of SLMs examined whether LS and SF separation persisted after accounting for shared task covariance (Supplementary Methods).

## RESULTS

### 1. Parcel correlations and measurement structure

Figure 1 displays the raw and CCM+-residualized parcel correlation matrices. Within-domain parcel correlations, ranging from 0.68 to 0.91 for raw parcels and 0.63 to 0.86 after adjustment, exceeded between-domain correlations. EF parcels showed relatively broad associations with other domains, motivating their selection as the primary S-1 reference domain. Mean between-domain correlation declined from approximately 0.40 to 0.27 after demographic adjustment, while the domain relationships were largely preserved. Bifactor CFA evaluated whether these patterns reflected distinguishable domain-specific covariance.

**Figure 1.**
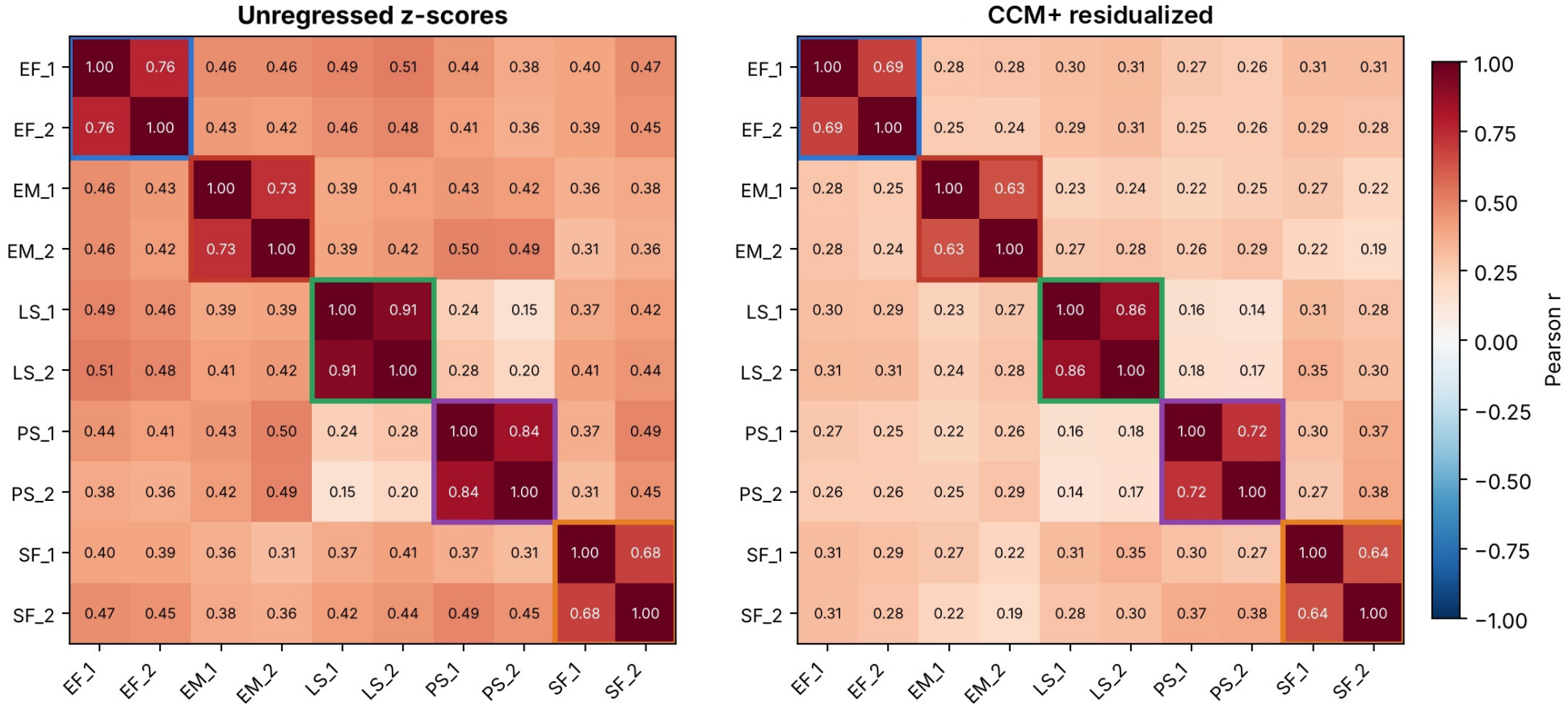
Inter-parcel correlations for raw (left) and demographically adjusted (right) CCAB scores at baseline (n = 2,157). Each domain is represented by two multitask parcels.

### 2. Primary bifactor model

The EF-referenced bifactor-(S-1) model (Figure 2A) fit the raw parcels well (robust CFI = 0.990, RMSEA = 0.052, SRMR = 0.019), with all non-reference domains showing substantial specific-factor loadings (0.79–0.80 for PS, 0.78 for LS, 0.68–0.70 for EM, and 0.66–0.68 for SF). CCM+ demographic residualization (Figure 2B) improved fit (CFI = 0.991, RMSEA = 0.041, SRMR = 0.018), with specific-factor loadings increasing for LS (0.85–0.86), EM (0.72–0.73), and SF (0.71–0.72). In addition, residualization reduced general-factor loadings of non-EF parcels by approximately one-third, from 0.43–0.57 to 0.31–0.37. The four specific factors were related but not redundant (see Figure 2 insets). LS–SF correlated 0.27 in raw scores and 0.30 after CCM+ adjustment; correlations between other specific factors ranged from −0.05 to 0.42 in raw scores and from 0.08 to 0.39 after CCM+ adjustment.

**Figure 2A.**
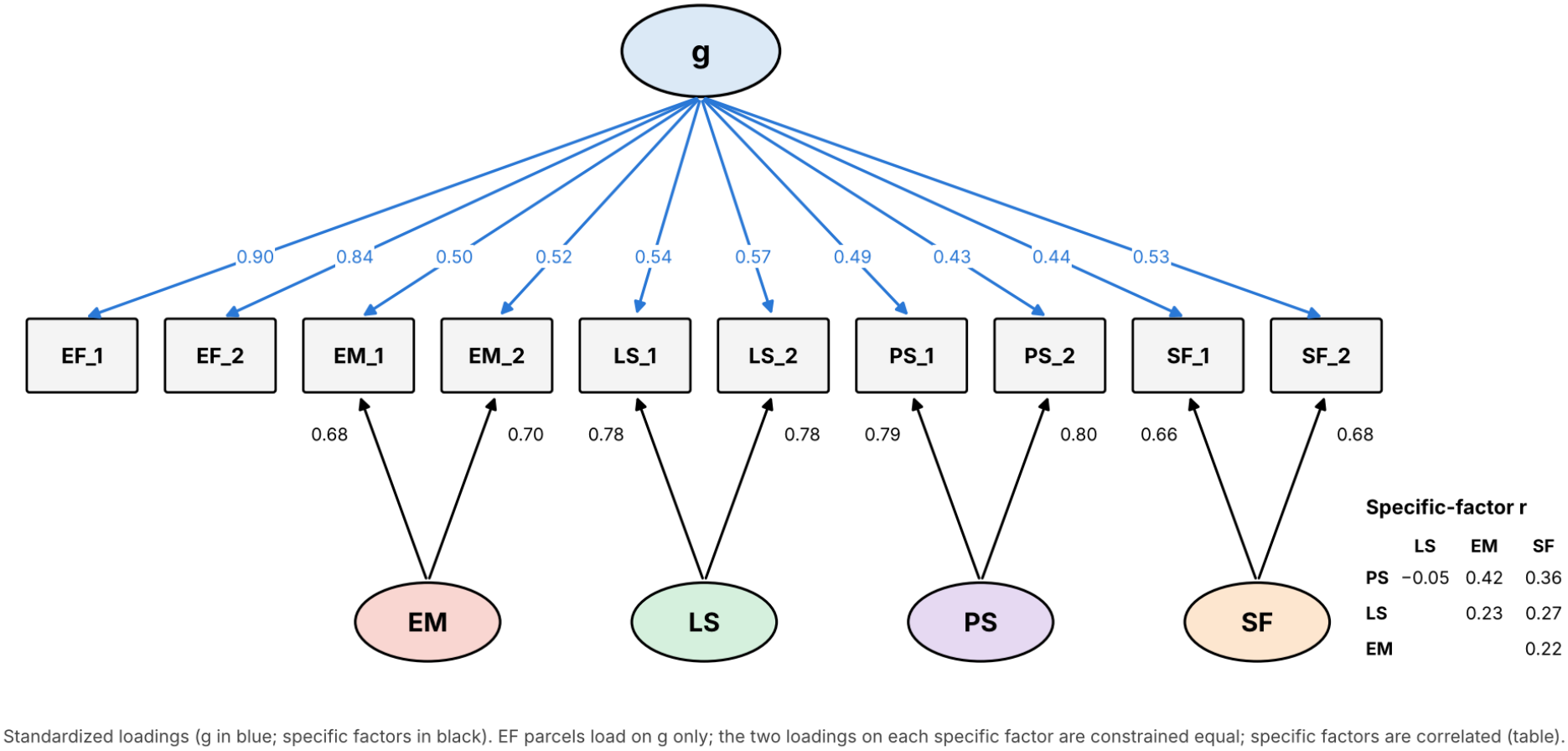
EF-referenced bifactor-(S-1) CFA for raw parcels (n = 2,157). Blue paths represent loadings on the EF-referenced general factor and black paths represent specific-factor loadings; specific factors may correlate. Unstandardized specific-factor loadings were constrained equal within each parcel pair.

**Figure 2B.**
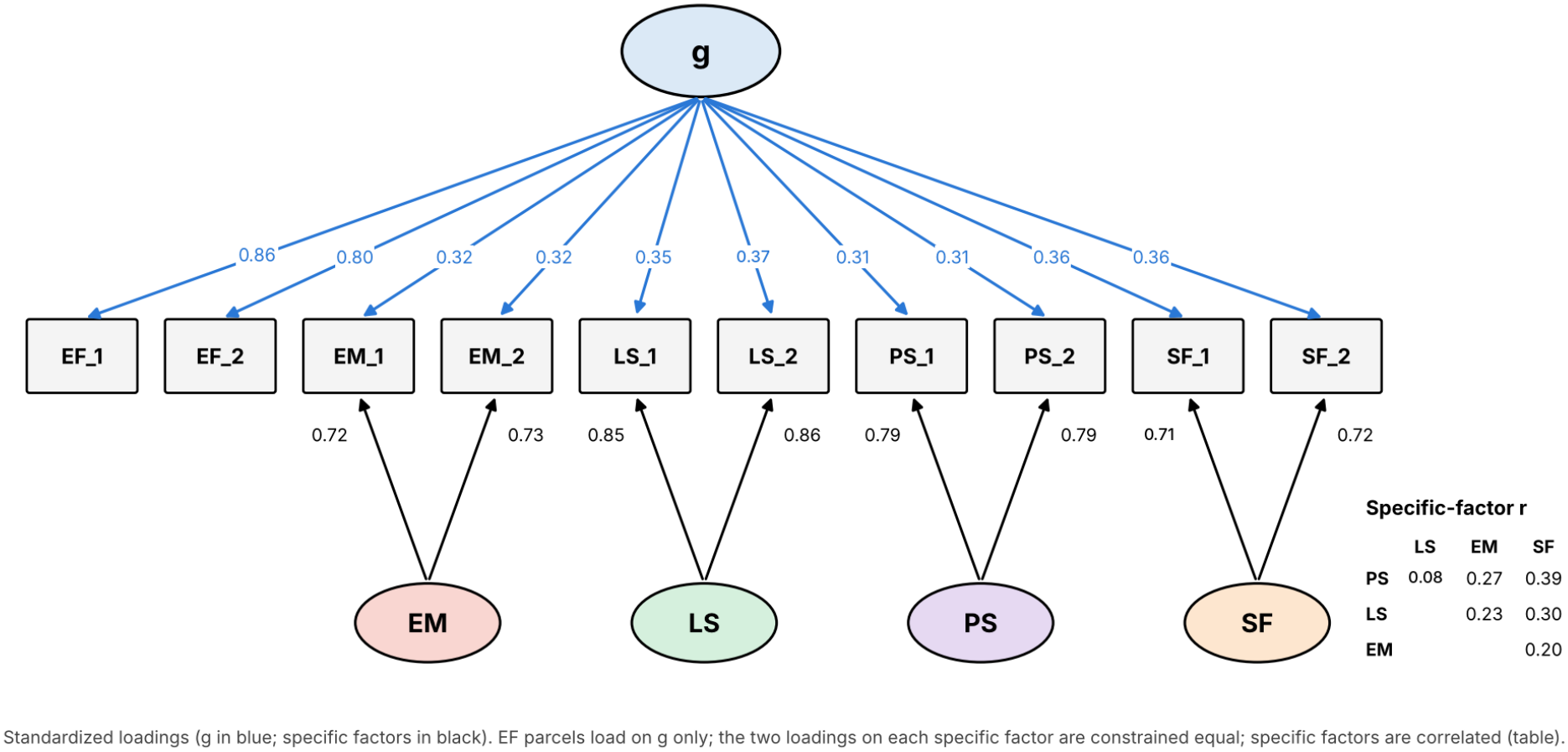
EF-referenced bifactor-(S-1) CFA for demographically residualized parcels. Specific-factor loadings remain substantial while non-EF general-factor loadings are reduced. Equality constraints as in Figure 2A.

### 3. Discriminant tests of speech-related domains

Restricted-model comparisons further tested whether distinct SLM factors were needed. None of the six restricted models adequately reproduced the covariance structure of the five-domain residualized model (Table 2). Combining LS and SF into a single speech factor substantially worsened fit (ΔBIC = +914), as did merging LS with EM (+904) or SF with PS (+776). Eliminating LS or SF as separate factors caused even greater losses (+1,398 and +1,017, respectively). Eliminating both produced the poorest fit (CFI = 0.726, RMSEA = 0.197, ΔBIC = +2,550). All restricted models fitted significantly worse than the full model (scaled-shifted likelihood-ratio tests, all p < .001). Raw-score comparisons showed the same qualitative patterns (Supplementary Table S7).

### 4. Relations of conventional domains to LS and SF

LS and SF showed different associations with conventional cognitive domains (Figure 2, Table 3). In the primary EF-referenced model, PS correlated more strongly with SF before and after residualization (raw r = 0.36; CCM+ r = 0.39) than with LS (−0.05 and 0.08, respectively; Wald tests, both p < .001). In contrast, EM showed similar modest correlations with LS and SF (CCM+: 0.23 and 0.20). The preferential PS–SF association persisted when EM served as reference. With PS as the reference, EF correlated similarly with both factors (CCM+: LS 0.35, SF 0.34), while EM was more strongly associated with LS than SF (0.30 vs. 0.20, p = .002).

The PS–SF relationship depended partly on the speech task. After splitting SF into discursive speech timing and brief-response efficiency, PS correlated more strongly with brief responses (CCM+: 0.47 vs. 0.23; p < .001). Both correlations exceeded the corresponding PS–LS association (0.10), a pattern replicated in AEG-adjusted analyses (Supplementary Table S15). SLM factors also differed in their associations with vocabulary and age. In raw-score models, vocabulary was associated with EF-referenced g (standardized β = 0.48) and LS (β = 0.35), but not with SF (β = 0.03; Supplementary Table S20). Raw factor scores (regression-method estimates) also showed a much stronger age association for PS (r = −0.61) than SF (r = −0.15).

Importantly, before demographic adjustment the EF-referenced general factor together with the PS and EM specific factors accounted for 39% of the model-estimated common variance of LS parcels and 43% of SF parcels. However, after CCM+ residualization, these proportions declined to 20% and 33%, respectively. The proportions were nearly identical with PS or EM as the reference domain (39% and 43–44% before adjustment; 20% and 33% after). Thus, most of the model-estimated common variance in SLM factors LS and SF was not accounted for by conventional cognitive factors.

### 5. Validation of score assignments to domains

After CCM+ adjustment, data-driven EGA of the 92 individual measures identified nine communities, eight of which contained measures belonging to only one of the five theory-guided domains (76 of 92 measures; Supplementary Figure S3). Agreement between partitions was quantified with the adjusted Rand index (ARI), which compares the pairwise co-assignment of measures in two partitions, corrected for chance (Hubert & Arabie, 1985). The separation of each partition in the network was quantified with weighted modularity (Q), the proportion of edge weight falling within communities minus that expected by chance given each node’s total edge weight (Newman, 2006). The theory-guided domains agreed substantially with the EGA communities (ARI = 0.67 after CCM+ adjustment; 0.62 raw). Indeed, the modularity of the assigned five-domain partition (Q = 0.63) approached that of the nine-community data-derived partition (Q = 0.67), despite having four fewer communities. Moreover, 84 of 92 measures (91%) correlated more strongly with the remainder of their assigned domain than with any other domain (mean r = 0.47 vs. 0.24; Supplementary Table S10). Network structure was highly reproducible across random half-samples (ARI = 0.92; 0.83 raw). Finally, the assigned partition had higher modularity than all 2,000 random reassignments of individual measures (maximum Q = 0.10). It also exceeded all 2,000 random reassignments of intact tasks, which preserve the covariance among measures from the same task (maximum Q = 0.48, mean 0.35), and a partition of measures by test (Q = 0.57; Supplementary Table S9).

In 300 bootstrap resamples of CCM+ scores, the mean stability of measure-to-domain assignments was high for LS (1.00), EF (0.96), and PS (0.91), moderate for EM (0.77), and lower for SF (0.68). Within EM, list-learning accuracy and organization measures were more stable than digit span, figure recall, or list-recall response times. Within SF, all 12 discursive speech measures formed a stable community (1.00), whereas the brief-response timing measures were less stable (0.19–0.21). These analyses supported the broad organization while revealing substructure in SF and EM (Supplementary Tables S9–S10; Supplementary Figure S3).

#### Cross-task and multitrait–multimethod validation

Additional analyses tested whether the domains captured processes shared across tasks. When domain composites excluded all measures from the same test, all 18 PS measures, 15 of 18 LS measures, and all 20 SF measures continued to correlate most strongly with their assigned domains (Supplementary Table S10). Tasks contributing to more than one domain also divided largely along score type: digit-span accuracy measures aligned with EM, whereas digit-span timing measures aligned with SF; list-learning response times were divided between EM and SF.

Lexical-semantic and temporal features were often extracted from the same recordings but remained distinct. In a multitrait–multimethod analysis of the expanded battery (n = 1,035), six speech samples from two stories and picture description (immediate and delayed recall) were each scored for lexical content and timing, yielding 12 indicators. A correlated-uniqueness model allowed residual covariances among the lexical and temporal indicators from the immediate and delayed assessments of each elicitation task. The CCM+ model fit well (robust CFI = 0.993, RMSEA = 0.037), with LS and SF correlated at r = 0.42 (95% CI 0.33–0.51). Merging them into a single SLM factor markedly worsened fit (CFI = 0.938, ΔBIC = +385; Supplementary Table S11).

### 6. Generalization and sensitivity

#### Demographic adjustment and factor specificity

The five-domain EF-referenced structure fit well across raw, AEG-adjusted, and CCM+-adjusted scores. The AEG model (robust CFI = 0.993, RMSEA = 0.041, SRMR = 0.019; Supplementary Table S14) showed general-factor loadings of non-EF parcels (0.38–0.53) that more closely resembled raw (0.43–0.57) than CCM+ (0.31– 0.37) estimates. The explained common variance of the EF-referenced general factor declined from 0.45 in raw scores (0.42 after AEG adjustment) to 0.33 after CCM+ adjustment, whereas approximate specific-factor hierarchical omega increased from 0.63 to 0.79 for LS and from 0.53 to 0.62 for SF (raw vs. CCM+; Supplementary Table S6).

Vocabulary accounted for most of the difference between the AEG and CCM+ solutions with either EF or PS as the reference domain. With PS as the reference domain, the EF–LS correlation fell from 0.54 in raw scores to 0.36 with vocabulary adjustment alone and to 0.35 after CCM+ adjustment, whereas CCM+ adjustment without vocabulary (0.45) was similar to AEG (0.46). The EF–SF correlation similarly fell from 0.44 to 0.34 with vocabulary adjustment alone (Supplementary Table S13). Demographic correction therefore reduced shared verbal covariance without reducing the separation of the two SLM factors (LS–SF r = 0.27 raw and 0.30 after CCM+ adjustment in the EF-referenced model; 0.47 and 0.37 with PS as the reference).

#### Invariance, reference models, and parcel sensitivity

Across the two enrollment cohorts and strata defined by age, gender, education, race/ethnicity, and childhood English exposure, metric invariance was supported by practical change criteria. Scalar invariance was satisfactory across these groupings after CCM+ adjustment, in part because demographic adjustment removed mean-level group differences (Supplementary Tables S2–S4).

Across 100 balanced alternative task-to-parcel assignments, models converged without improper estimates. However, LS was sensitive to composition: assignments (n = 29) that separated immediate and delayed story recall from picture description and recall scores reduced its adjusted specific-factor loading to approximately 0.51, versus approximately 0.85 in the mixed-task parcels, indicating that part of the LS specific variance in the primary model reflected task-specific covariance. These findings indicate that the estimated contribution of conventional factors to LS common variance is sensitive to parcel composition. Other domains were more stable. Equal weighting by test retained acceptable fit (CFI = 0.975, RMSEA = 0.062) and rejected all LS/SF mergers or removals (ΔBIC = +243 to +462). Reassigning six recall-accuracy indicators from LS to EM also retained substantial LS loadings (0.83–0.84) and a large LS–EM merger penalty (ΔBIC = +1,263; Supplementary Table S12).

The LS–SF distinction was also recovered when PS or EM replaced EF as the S-1 reference factor. Every tested merger or omission of either SLM factor worsened fit (CCM+-adjusted ΔBIC = +729 to +1,919), and omission of both worsened fit further (+2,382 to +2,959; Supplementary Table S8), all far exceeding the ΔBIC > 10 criterion for very strong evidence (Raftery, 1995). The symmetrical bifactor model with orthogonal specific factors also fit less well than the EF-referenced solution (CCM+ CFI = 0.982, RMSEA = 0.052, ΔBIC = +49) but retained all five specific factors. Allowing the symmetrical model factors to correlate produced an improper solution (Supplementary Tables S8 and S17).

The expanded 2-day subsample (n = 1,035) retained acceptable fit before (robust CFI = 0.987, RMSEA = 0.065) and after CCM+ adjustment (CFI = 0.984, RMSEA = 0.059), with substantial LS (raw 0.73–0.74; CCM+ 0.84–0.86) and SF (0.69–0.70; 0.74–0.75) specific loadings despite the additional 40 measures (Supplementary Tables S5–S6; Supplementary Figures S2A–S2B).

## DISCUSSION

The present findings demonstrate that extracting speech and language measures during cognitive testing reveals dimensions of cognitive performance that are inadequately captured by conventional cognitive domains. Lexical-semantic production (LS) and temporal spoken fluency (SF) dimensions were robust factors distinct from executive function (EF), episodic memory (EM), and processing speed (PS). Neither LS nor SF could be adequately absorbed into conventional domains. Moreover, combining them into one speech factor or eliminating either or both produced substantial misfit. After comprehensive demographic adjustment, conventional cognitive factors accounted for only 20% of model-estimated common variance in LS and 33% in SF. Thus, although speech and language measures correlated with conventional cognitive performance, these associations captured only a fraction of the systematic individual differences reflected in the SLMs. LS and SF measures preserved distinguishable dimensions that would otherwise be obscured by conventional domain scores or a unitary speech composite.

### Two speech-related dimensions beyond conventional domains

The deterioration in model fit after merging LS with SF (ΔBIC = +914), LS with EM (+904), or SF with PS (+776) shows the distinctive contribution of SLMs: removing both LS and SF led to particularly poor fit (ΔBIC = +2,550). Conversely, SLM factors accounted for relatively modest proportions of variance in conventional cognitive factors. After CCM+ adjustment, LS and SF jointly accounted for 15–18% of specific-factor variance in PS, 7–10% in EM, and 17% in EF across alternative reference models.

### LS and SF domains

LS and SF showed distinguishable associations with conventional cognitive domains. SF was consistently more closely related to PS than was LS, while LS was more strongly associated with vocabulary. The preferential PS–SF association that we found also agrees with reported associations of articulation and speech rate with speeded cognition (Manderson et al., 2025; Rodríguez-Aranda & Jakobsen, 2011), while the association of LS with vocabulary is consistent with studies of written production (Rabaglia & Salthouse, 2011). LS largely reflected the amount and informational content of connected speech, including word counts, keyword matches, n-gram overlap, and lexical statistics. In contrast, SF represented articulation, pausing, and timing of both discourse and brief spoken responses. Their separation is consistent with psycholinguistic distinctions between message/lexical formulation and temporal-articulatory implementation (Dell, 1986; Levelt, 1989).

With PS as the reference domain, LS was more strongly related to EM than was SF, while EF related similarly to LS and SF. Similarly, Heitz et al. (2026) reported that speech characteristics predicted conventional language and executive composites better than psychomotor speed or verbal memory. Their language composite was dominated by semantic category fluency, aligning closely with our EF reference, and their acoustic features, including pause and rate measures, predicted speed somewhat better than linguistic SLMs. These contrasts support the separation of lexical-semantic organization and temporal speech efficiency as overlapping but distinguishable capacities.

### Cross-task validity and measurement breadth

A major strength of the current study was dense, process-level measurement across heterogeneous tasks. In contrast to batteries whose domain factors are defined by only a few task-specific summary scores, the CCAB included 11–25 component measures per domain. Previous factor analyses of conventional batteries using sparser indicator sets have faced difficulties in bifactor modeling of cognitive domains (Kiselica et al., 2020; Matusz et al., 2025).

Multiple elicitation tasks proved particularly important for interpreting speech dimensions. Individual speech measures showed variable reliability (next-day r = 0.38–0.82; 12-month r = 0.34–0.72, n = 287–302; Supplementary Methods), and lexical-content scores had appreciable task-specific covariance: cross-story LS correlations averaged about 0.45, versus 0.31 between stories and picture description. In contrast, SF correlations were similar across all discursive task pairs (approximately 0.39–0.41; Supplementary Table S11). Content and timing measures from the same recording were more strongly associated than those from different recordings, consistent with shared elicitation effects. Repeated sampling has also proved useful in previous speech-based cognitive studies (Heitz et al., 2026), whereas latent speech factors from a single picture-description task have shown more modest retest stability (Mueller, Koscik, et al., 2018).

The results also qualify the breadth of the LS and SF factors. SF measures from discursive speech tasks formed a highly stable network community, while brief-response SF efficiency measures (naming, reading aloud, digit span, Stroop, and list learning) overlapped more with processing speed and memory measures. LS was also sensitive to how picture-description and story-recall measures were combined into parcels.

Nevertheless, the LS–SF distinction survived task-level multitrait–multimethod analyses that explicitly modeled shared elicitation covariance.

Parceling remains a methodological limitation. Both parcel correlations and data-driven EGA supported broad cross-task domain structure, with EGA detecting finer subcommunities largely within the five a priori domains. Moreover, the five a priori domains captured most of the network modularity identified by the finer-grained EGA partition. However, combining heterogeneous measures into two indicators per domain can suppress cross-loadings or local dependencies, and equal-loading constraints simplify the measurement structure.

Accordingly, stability across alternative parcels, network analyses of individual measures, and multitrait–multimethod models provide complementary rather than definitive validation.

### Demographic adjustment and reference dependence

Comprehensive demographic adjustment reduced the covariance represented by the reference-defined general factor and increased the relative contribution of the specific factors without changing their separability, whereas conventional AEG adjustment gave solutions more similar to raw scores than to CCM+. This reflected the strong association of vocabulary with LS and EF (category fluency). Factors separated clearly in raw and demographically corrected scores, with improved fit and scalar invariance after CCM+ correction, partly reflecting the removal of group mean differences.

The S-1 reference limits the interpretation of the general factor. In the primary model, 24 of 25 EF measures came from category fluency. Thus, g was anchored to semantic retrieval rather than to unrestricted general cognitive ability or a comprehensive executive-function construct. Category fluency is known to depend on both linguistic knowledge and executive retrieval processes (Shao et al., 2014; Whiteside et al., 2016), consistent with its strong correlation with vocabulary seen here. Importantly, alternative PS- and EM-referenced models and symmetrical bifactor analyses all retained separable LS and SF factors, although specific-factor correlations and magnitudes varied with the reference definition.

### Cognitive implications

Unlike conventional neuropsychological tasks that are often designed to isolate individual cognitive operations, discursive speech requires the continuous, parallel execution and temporal coordination of multiple processes, including conceptual formulation, semantic retrieval, lexical selection, syntactic construction, phonological encoding, motor programming, and error monitoring (Levelt, 1989). These processes operate over different timescales and require the maintenance of a discourse-level representation as linguistic and articulatory units are planned and executed. Consequently, speech production reflects not only the capacities of component cognitive systems but also the efficiency and temporal precision of their integration. Although many conventional cognitive tasks require the coordination of multiple processes, discursive speech places particularly stringent demands on continuous process synchronization across timescales ranging from milliseconds to minutes. Thus, quantifying the temporal microstructure of speech provides information about the dynamics of cognitive processing that is largely inaccessible through conventional accuracy and completion-time scores. Moreover, because discursive speech is central to everyday social and occupational functioning, its analysis has substantial ecological relevance. The differentiation of LS and SF from conventional cognitive domains suggests that the cognitive operations underlying the formulation and production of speech are incompletely represented in traditional neuropsychological assessments.

The cognitive factors identified here also differed in their associations with age. In the raw-score solution, PS factor scores were strongly associated with age (r = −0.61) and EM moderately (r = −0.30), whereas SF was only modestly associated (r = −0.15; −0.19 controlling for vocabulary) and LS showed a slight positive association (r = 0.23; 0.13 controlling for vocabulary; Supplementary Figure S1). Thus, although SF correlated with PS, its correlation with age was only about one quarter as large. In discursive speech, articulation rate was lower in older participants (r = −0.21 to −0.26), whereas overall speech rate differed little (r = −0.05 to −0.10), because older participants spent a smaller proportion of time pausing (r = −0.09 to −0.14). The age difference in pausing was not significant after controlling for vocabulary, education, and demographic factors (standardized β = −0.03, p = .09), whereas higher vocabulary was strongly associated with less pausing (β = −0.32; Supplementary Tables S18–S19). In contrast, oral reading rate for a story, with an externally imposed structure, showed the largest age association among SF components (r = −0.39). The relative preservation of discursive speech rate may therefore reflect the flexibility of self-generated speech, in which accumulated lexical knowledge and adjustments in linguistic formulation may partially offset age-related articulatory slowing.

The positive association of LS with age is consistent with age-related differences in lexical diversity and sophistication in written discourse (Rabaglia & Salthouse, 2011). However, greater output reflected differences in discourse strategy in picture description (older participants talked more), whereas most lexical measures from story recall showed little association with age. Although these cross-sectional associations may partly reflect cohort differences, the divergent age profiles further distinguish LS and SF from conventional cognitive domains and from each other.

In a companion analysis of spontaneous autobiographical event recall in 696 participants from the same cohort, lexical measures from event recall correlated more strongly with those from picture description (r = 0.51–0.57) than with those from story recall (r = 0.19–0.38), suggesting that LS task dependence may reflect differences between self-generated speech content and the recall of previously presented information (Woods et al., in preparation). Pause ratios in the autobiographical task, like lexical measures, correlated more strongly with those from picture description than with those from story recall (r = 0.49–0.53 vs. 0.33–0.39), consistent with the additional memory-retrieval demands imposed by story recall. In contrast, articulation rate correlated similarly across picture description and story recall (r = 0.64 and 0.59, respectively), suggesting that it represents a relatively stable speaker characteristic. Thus, although articulation rate and pausing both contribute to SF, they may reflect partially distinguishable processes that differ in their sensitivity to task demands.

### Clinical implications

The present results suggest testable hypotheses about the clinical utility of LS and SF scores. First, because conventional cognitive factors accounted for only 20–33% of model-estimated common variance in LS and SF after demographic adjustment, disproportionately low LS or SF scores may identify speech- and language-specific impairments that are not detected with conventional cognitive scores. Second, the relative severity of LS and SF impairments should differ across neurological disorders. Conditions predominantly affecting semantic knowledge, such as semantic-variant primary progressive aphasia, may disproportionately impair LS, whereas disorders predominantly affecting motor speech production, including amyotrophic lateral sclerosis with bulbar involvement and parkinsonian syndromes, may disproportionately impair SF. Other disorders, including the logopenic and nonfluent/agrammatic variants of primary progressive aphasia, may affect both dimensions through different combinations of impaired lexical retrieval, phonological processing, grammatical formulation, and motor speech production (Gorno-Tempini et al., 2011). Third, because articulation rate behaved as a relatively stable speaker characteristic across tasks, whereas pausing was more dependent on elicitation conditions, their separate analysis may help differentiate articulatory impairment from linguistic formulation or memory-retrieval difficulties. Fourth, in the present sample, slower articulation in older adults was accompanied by proportionally less pausing, and reduced pausing was associated with larger vocabularies. Excessive pausing relative to demographic expectations may therefore provide a sensitive marker of cognitive-linguistic decline, consistent with the speech abnormalities reported in MCI and preclinical AD (Hajjar et al., 2023; Mueller et al., 2021; Richard et al., 2024). Finally, lexical measures from autobiographical event recall were only weakly associated with episodic memory after vocabulary was controlled (r = 0.08–0.12), and less so than those from story recall or picture description (r = 0.15–0.28; Woods et al., in preparation). Clinical assessments may therefore benefit from including self-generated narratives, such as autobiographical recall, to help distinguish lexical-semantic from memory impairment. These hypotheses warrant prospective evaluation in clinical populations.

## Limitations

Several limitations qualify the findings. The sample was concentrated in Northern California, and the results may not generalize to other regions or language backgrounds. CFA, demographic modeling, and parcel construction used overlapping participants; the expanded-battery analysis was performed in a subset, not an independent cohort. Data-driven network analyses provide complementary internal evidence but not external confirmation. Only 37 participants (1.7%) had fewer than 12 years of education, so the least-educated stratum is under-represented. The conventional cognitive domains did not contain an independent language-comprehension factor, so LS has not been shown to be distinct from conventional language constructs.

Moreover, task-specific dependencies and the sensitivity of LS loadings to parcel composition limit interpretations of domain-specific variance. The accuracy of automated transcription may vary with accent, articulation, demographic characteristics, and recording quality, which could influence the measurement structure. In addition, although CCM+ adjustment improved the differentiation of domains, it has not been shown that CCM+-adjusted scores optimally identify clinical impairment; vocabulary adjustment could remove clinically relevant variance in patients whose vocabulary has itself declined.

Finally, these results only demonstrate psychometric dimensionality in a normative community sample. Prospective studies are needed to determine whether LS and SF add diagnostic information beyond conventional CCAB scores in neurodegenerative disease, are reproducible across demographic and linguistic contexts, and show interpretable disease-specific trajectories.

## CONCLUSION

Quantifying speech and language during comprehensive cognitive assessment reveals two distinguishable dimensions—lexical-semantic production (LS) and temporal spoken fluency (SF)—that were not adequately represented by conventional cognitive factors or by a single speech factor. Separate LS and SF scores preserve psychometrically distinct information and are promising tools in the evaluation of disorders affecting cognition, speech, and language.

## DECLARATIONS

### Ethics

All procedures were approved by WCG Institutional Review Board (protocol 20201196); participants provided written informed consent.

### Clinical trial registration

ClinicalTrials.gov identifier NCT04800588.

### Data availability

Data are available from the corresponding author on reasonable request, subject to applicable consent and access restrictions.

### Author contributions

All authors contributed to study conception, design, analysis, or interpretation and approved the submitted manuscript.

### Use of artificial intelligence

Large language models (Claude, Anthropic; ChatGPT, OpenAI) assisted with statistical programming, figure generation, literature identification, and editing. The authors specified the analyses, verified code and numerical results, checked references, and accept responsibility for the manuscript.

## REFERENCES

Alexopoulou, Z.-S., Köhler, S., Mallick, E., Tröger, J., Linz, N., Spruth, E., Fliessbach, K., Bartels, C., Rostamzadeh, A., Glanz, W., Incesoy, E. I., Butryn, M., Kilimann, I., Sodenkamp, S., Munk, M. H. J., Osterrath, A., Esser, A., Roeske, S., Frommann, I., … König, A. (2025). Speech-based digital cognitive assessments for detection of mild cognitive impairment: Validation against paper-based neurocognitive assessment scores. Journal of Alzheimer’s Disease, 13872877251343296. 10.1177/13872877251343296

Berthier, M. L., Sosa-Welford, A., Orozco-Arroyave, J. R., López-Barroso, D., Torres-Prioris, M. J., Dávila, G., & García, A. M. (2026). Speech and language outcome measures in clinical trials of Alzheimer’s and Parkinson’s diseases. Expert Review of Neurotherapeutics, 26(1), 15–34. 10.1080/14737175.2025.2600616

Chen, F. F. (2007). Sensitivity of Goodness of Fit Indexes to Lack of Measurement Invariance. Structural Equation Modeling: A Multidisciplinary Journal, 14(3), 464–504. 10.1080/10705510701301834

Chen, X., Chen, J., Pan, X., Zhang, X., & Feng, S. (2026). Novel applications of spoken language corpora: an automated screening method for cognitive ability based on grammatical features. Humanities and Social Sciences Communications, 13(1), 916. 10.1057/s41599-026-07258-0

Christensen, A. P., & Golino, H. (2021). Estimating the Stability of Psychological Dimensions via Bootstrap Exploratory Graph Analysis: A Monte Carlo Simulation and Tutorial. Psych, 3(3), 479–500.

Dell, G. S. (1986). A spreading-activation theory of retrieval in sentence production. Psychological Review, 93(3), 283.

Ding, H., Lister, A., Karjadi, C., Au, R., Lin, H., Bischoff, B., & Hwang, P. H. (2024). Detection of Mild Cognitive Impairment From Non-Semantic, Acoustic Voice Features: The Framingham Heart Study. JMIR Aging, 7, e55126. 10.2196/55126

Eid, M., Geiser, C., Koch, T., & Heene, M. (2017). Anomalous results in G-factor models: Explanations and alternatives. Psychological Methods, 22(3), 541–562. 10.1037/met0000083

Fraser, K., Meltzer, J. A., & Rudzicz, F. (2016). Linguistic Features Identify Alzheimer’s Disease in Narrative Speech. Journal of Alzheimer’s Disease, 49, 407–422.

Golino, H. F., & Demetriou, A. (2017). Estimating the dimensionality of intelligence like data using Exploratory Graph Analysis. Intelligence, 62, 54–70. 10.1016/j.intell.2017.02.007

Gorno-Tempini, M. L., Hillis, A. E., Weintraub, S., Kertesz, A., Mendez, M., Cappa, S. F., Ogar, J. M., Rohrer, J. D., Black, S., Boeve, B. F., Manes, F., Dronkers, N. F., Vandenberghe, R., Rascovsky, K., Patterson, K., Miller, B. L., Knopman, D. S., Hodges, J. R., Mesulam, M. M., & Grossman, M. (2011). Classification of primary progressive aphasia and its variants. Neurology, 76(11), 1006–1014. 10.1212/WNL.0b013e31821103e6

Hajjar, I., Okafor, M., Choi, J. D., Moore Ii, E., Abrol, A., Calhoun, V. D., & Goldstein, F. C. (2023). Development of digital voice biomarkers and associations with cognition, cerebrospinal biomarkers, and neural representation in early Alzheimer’s disease. Alzheimer’s & Dementia: Diagnosis, Assessment & Disease Monitoring, 15(1), e12393. 10.1002/dad2.12393

He, D., Langhough, R. E., Van Hulle, C., Basche, K., Jonaitis, E., Wilson, R., Hermann, B., Zetterberg, H., Johnson, S., & Mueller, K. D. (2025). Development of language composites for enhanced sensitivity to multiple plasma biomarkers. Alzheimer’s & Dementia, 21(12), e70975. 10.1002/alz.70975

Heitz, J., Engler, I. M., & Langer, N. (2026). Towards a speech-based digital biomarker for cognitive impairment: speech as a proxy for cognitive assessment. npj Digital Medicine, 9(1), 179. 10.1038/s41746-026-02360-8

Hubert, L., & Arabie, P. (1985). Comparing partitions. Journal of Classification, 2(1), 193–218. 10.1007/BF01908075

Ikeuchi, K., Ohtsuki, T., Cohn, M., Weakley, A., Ishihara, Y., Hoang, J., Kishimoto, T., Farias, S. T., Vonk, J. M., & Chuah, C.-N. (2026). Cross-Linguistic Acoustic Biomarkers of Cognitive Impairment Across Interactive and Single-Speaker Speech Tasks. arXiv preprint 2611.17710.

Kiselica, A. M., Webber, T. A., & Benge, J. F. (2020). The Uniform Dataset 3.0 Neuropsychological Battery: Factor Structure, Invariance Testing, and Demographically Adjusted Factor Score Calculation. Journal of the International Neuropsychological Society, 26(6), 576–586. 10.1017/S135561772000003X

König, A., Tröger, J., Mallick, E., Linz, N., Ritchie, C., Gregory, S., Hunter, M., Johnson, K., Benavides, G. S., Grau-Rivera, O., Radoi, A., Porta-Mas, C., Köhler, S., Teipel, S., Hansson, O., Tideman, P., Wuestefeld, A., & Palmqvist, S. (2026). Speech-based digital cognitive assessment for clinical trials: Detecting cognitive impairment stages and AD biomarker relations across European cohorts. Alzheimer’s & Dementia, 22(5), e71462. 10.1002/alz.71462

Levelt, W. J. M. (1989). Speaking: From intention to articulation. MIT Press.

Manderson, L., Krzeczkowska, A., Kuschmann, A., Lowit, A., & Nicholls, L. A. B. (2025). A systematic review of the relationships amongst older adults’ cognitive and motor speech abilities. Journal of Communication Disorders, 115, 106510. 10.1016/j.jcomdis.2025.106510

Matusz, E. F., Fiala, J., Kiselica, A. M., Rosselli, M., Armstrong, M. J., Holgerson, A. A., Levy, S.-A., Arias, F., Vélez-Uribe, I., Duara, R., Curiel Cid, R. E., Loewenstein, D. A., Smith, G. E., Marsiske, M., & Asken, B. M. (2025). Cognitive factor structure of the NACC UDS-3 neuropsychological battery across ethno-racial, linguistic, and cognitive status groups. The Clinical Neuropsychologist, 1–23. 10.1080/13854046.2025.2576154

Mayer, M. (2019). missRanger: Fast imputation of missing values. R package version, 2(0).

Mueller, K. D., Hermann, B., Mecollari, J., & Turkstra, L. S. (2018). Connected speech and language in mild cognitive impairment and Alzheimer’s disease: A review of picture description tasks. Journal of Clinical and Experimental Neuropsychology, 40(9), 917–939. 10.1080/13803395.2018.1446513

Mueller, K. D., Koscik, R. L., Clark, L. R., Hermann, B. P., Johnson, S. C., & Turkstra, L. S. (2018). The Latent Structure and Test–Retest Stability of Connected Language Measures in the Wisconsin Registry for Alzheimer’s Prevention (WRAP). Archives of Clinical Neuropsychology, 33(8), 993–1005. 10.1093/arclin/acx116

Mueller, K. D., Van Hulle, C. A., Koscik, R. L., Jonaitis, E., Peters, C. C., Betthauser, T. J., Christian, B., Chin, N., Hermann, B. P., & Johnson, S. (2021). Amyloid beta associations with connected speech in cognitively unimpaired adults. Alzheimer’s & Dementia: Diagnosis, Assessment & Disease Monitoring, 13(1), e12203. 10.1002/dad2.12203

Newman, M. E. J. (2006). Modularity and community structure in networks. Proceedings of the National Academy of Sciences, 103(23), 8577–8582. 10.1073/pnas.0601602103

Rabaglia, C. D., & Salthouse, T. A. (2011). Natural and constrained language production as a function of age and cognitive abilities. Language And Cognitive Processes, 26(10), 1505–1531. 10.1080/01690965.2010.507489

Raftery, A. E. (1995). Bayesian model selection in social research. Sociological methodology, 111–163.

Richard, A. B., Lelandais, M., Reilly Karen, T., & Jacquin-Courtois, S. (2024). Linguistic Markers of Subtle Cognitive Impairment in Connected Speech: A Systematic Review. Journal of Speech, Language, and Hearing Research, 67(12), 4714–4733. 10.1044/2024_JSLHR-24-00274

Rodríguez-Aranda, C., & Jakobsen, M. (2011). Differential Contribution of Cognitive and Psychomotor Functions to the Age-Related Slowing of Speech Production. Journal of the International Neuropsychological Society, 17(5), 807–821. 10.1017/S1355617711000828

Rosseel, Y. (2012). lavaan: An R package for structural equation modeling. Journal of Statistical Software, 48, 1–36.

Satorra, A. (2000). Scaled and Adjusted Restricted Tests in Multi-Sample Analysis of Moment Structures. In R. D. H. Heijmans, D. S. G. Pollock, & A. Satorra (Eds.), Innovations in Multivariate Statistical Analysis: A Festschrift for Heinz Neudecker (pp. 233–247). Springer US. 10.1007/978-1-4615-4603-0_17

Satorra, A., & Bentler, P. M. (2001). A Scaled Difference Chi-Square Test Statistic for Moment Structure Analysis. Psychometrika, 66(4), 507–514. 10.1007/BF02296192

Shao, Z., Janse, E., Visser, K., & Meyer, A. S. (2014). What do verbal fluency tasks measure? Predictors of verbal fluency performance in older adults. Frontiers in Psychology, Volume 5 – 2014. 10.3389/fpsyg.2014.00772

Skirrow, C., Meepegama, U., Weston, J., Miller, M. J., Nosheny, R. L., Albala, B., Weiner, M. W., & Fristed, E. (2024). Storyteller in ADNI4: Application of an early Alzheimer’s disease screening tool using brief, remote, and speech-based testing. Alzheimers Dement, 20(10), 7248–7262. 10.1002/alz.14206

Whiteside, D. M., Kealey, T., Semla, M., Luu, H., Rice, L., Basso, M. R., & Roper, B. (2016). Verbal Fluency: Language or Executive Function Measure? Applied Neuropsychology: Adult, 23(1), 29–34. 10.1080/23279095.2015.1004574

Woods, D., Pebler, P., Johnson, D. K., Herron, T., Hall, K., Blank, M., Geraci, K., Williams, G., Chok, J., Lwi, S., Curran, B., Schendel, K., Spinelli, M., & Baldo, J. (2024). The California Cognitive Assessment Battery (CCAB). Frontiers in Human Neuroscience, 17. 10.3389/fnhum.2023.1305529

Woods, D. L., Blank, M., Geraci, K., Herron, T. J., Jaramillo, I., Boghossian, A. L., Johnson, D. K., Richards, E. L., Pebler, P., & Hall, K. (2025). Advances in automated speech transcription during cognitive testing. Poster presented at AAIC 2025. Zenodo 10.5281/zenodo.22062007

Woods, D. L., Blank, M., Hall, K., Jaramillo, I., Geraci, K., & Pebler, P. (2026). The Vocabulary Test of the California Cognitive Assessment Battery (CCAB) medRxiv. 10.64898/2026.10.25.26366434

Woods, D. L., Hall, K., Jaramillo, I., Blank, M., Geraci, K., Pebler, P., & Johnson, D. K. (2026). Comprehensive Demographic Correction Improves Sensitivity and Reduces Bias in Cognitive Assessment. medRxiv. 10.64898/2026.06.27.26356750

