## Supplemental material for "Distinct Lexical-Semantic and Spoken-Fluency Dimensions of Cognitive Performance"

#### SUPPLEMENTARY METHODS

##### Preprocessing and parcel-level adjustment

Scores were sign-oriented, transformed where appropriate (including log transforms of temporal measures), winsorized at the 0.5th and 99.5th percentiles, standardized using the normative cohort, and subjected to an additional extreme-z bound. Participants with >25% missing scores were excluded; other missing scores were imputed with missRanger. For the main correction, the candidate predictors were age, $age^2$ orthogonalized to age, gender, vocabulary, three education contrasts, childhood English exposure, computer use, daily medication use, and four race/ethnicity contrasts. At the individual-measure level, LASSO at λ1se was repeated in 100 random 80% subsamples; terms selected in at least 60% of subsamples with absolute standardized coefficient >0.05 were refitted by OLS. Parcels were formed from raw standardized measures, then the same selection procedure was applied to the composite parcels before standardization. A sensitivity correction using all predictors gave effectively unchanged model fit and loadings.

##### Parcel assembly and reassignment

Within each theoretical domain, tasks and scores were assigned to two balanced parcels, largely keeping scores from the same task in a single parcel. Each domain-specific factor was identified by two parcel indicators with equal unstandardized specific-factor loadings. For parcel-sensitivity analysis, tasks were reassigned across the two parcels 100 times, balancing score counts; verbal-fluency categories were treated as separate tasks. Both raw and residualized S-1 models were refitted. All 100 configurations converged without Heywood cases. Median raw robust CFI was 0.985 (2.5th–97.5th percentiles 0.965–0.995) and RMSEA 0.061 (0.038–0.085); after residualization the corresponding medians were 0.985 (0.950–0.996) and 0.049 (0.023–0.078). LS was most sensitive to assignment: 29 configurations grouped the immediate/delayed stories separately from the picture-description tasks, with LS specific loadings of approximately 0.51 after correction instead of approximately 0.85 in the primary balanced assignment.

##### Sensitivity to measure assignment and test weighting

Two further analyses addressed the assignment of recall-based scores and the weighting of tests within parcels. For comparability, all parcels in these analyses, including a baseline, were rebuilt from the 92 measure z-scores (mean of constituent scores, standardized), and residualized parcels were obtained by ordinary least-squares regression on the 14 CCM+ demographic terms; the rebuilt baseline therefore differs slightly from the primary solution (residualized CFI = 0.989 vs. 0.991). (a) Recall accuracy from story and picture tasks was assigned to EM: the six recall-accuracy scores in LS—keyword matches and 3-gram overlap with the source story for Logical Memory immediate and delayed recall, and keyword matches for picture description immediate and delayed recall—were moved to the EM parcels, preserving the task pairing of the LS parcels (EM_1: picture description immediate and Logical Memory delayed recall; EM_2: Logical Memory immediate and picture description delayed recall). LS retained word count, Honoré’s statistic and word entropy. A second variant moved only the four Logical Memory accuracy scores. (b) Task-balanced parcels: within each parcel, constituent scores were first averaged within test, and the test means were then averaged with equal weight, so that each test contributed equally regardless of its number of scores. Each variant was fitted as the EF-referenced bifactor-(S-1) model with equal within-pair specific loadings and compared with the merged and single-removal models of the main analysis by ΔBIC and scaled-shifted difference tests.

Moving the recall-accuracy scores to EM left LS essentially unchanged (residualized specific loading 0.83–0.84 vs. 0.85) and strengthened its separation from EM ($\Delta$BIC for the LS + EM merger +1,263 vs. +900), although the LS–EM correlation increased from 0.24 to 0.51 and fit was slightly poorer (RMSEA = 0.054 vs. 0.043); the recall-accuracy scores therefore share variance with both domains. Task-balanced parcels lowered the specific loadings (residualized LS 0.79, SF 0.67–0.69, PS 0.69–0.70, EM 0.63–0.64) and the $\Delta$BIC of the restricted models (+243 to +462), but overall fit remained acceptable (CFI = 0.975, RMSEA = 0.062) and every merger or removal of LS or SF was still rejected. Equal weighting gives tests that contribute a single score (for example, Semantic Stroop accuracy, which becomes half of EF_2) the same weight as tests contributing up to 12 scores, which is likely to reduce parcel reliability (Supplementary Table S12).

#### Estimation, invariant-parameter constraints, and auxiliary outcomes

Models were fitted with robust maximum likelihood (MLR) in lavaan. Specific factors were orthogonal to the reference-defined general factor and correlated with one another. Multi-group tests constrained loadings (metric step) and then intercepts (scalar step), allowing latent variances and means in the remaining groups to vary as appropriate. Fit-change criteria were $\Delta\text{CFI} \geq -0.010$ and $\Delta\text{RMSEA} \leq +0.015$. Nested restricted models were compared with the Satorra (2000) scaled-shifted difference test, and multigroup invariance models with the Satorra–Bentler (2001) scaled difference test, rather than by subtracting separately scaled model $\chi^2$ values. The vocabulary coefficients were conditional regression paths estimated in the raw solution, not additional measurement loadings (Supplementary Table S20). Factor scores used for the age and vocabulary correlations (Supplementary Figure S1) were regression-method estimates (lavPredict in lavaan).

Model-based omega, hierarchical omega, H, ECV, and PUC were calculated descriptively from the standardized loadings. Their interpretation is limited because the S-1 factor is reference-defined, non-reference specific factors are correlated, and each specific factor has only two parcels. In this model the 41 of 45 between-parcel pairs classified as “uncontaminated” fix PUC at 0.91 by construction; PUC is consequently not an independent empirical finding.

#### Validation of domain assignments

Network analysis. Exploratory graph analysis (EGA) was applied to the 92 core measures, separately for raw z-scores and CCM+ residualized scores. A Gaussian graphical model was estimated with the graphical lasso, the penalty being selected by the extended Bayesian information criterion ($\gamma = 0.5$) from a logarithmic grid, and communities were identified with the walktrap algorithm (four steps) on absolute edge weights. Agreement between communities and the assigned domains was quantified with the adjusted Rand index (ARI), and the cohesion of each partition with weighted modularity (Q). The assigned partition was compared with (a) 2,000 random reassignments of individual measures to domains of the same sizes; (b) 2,000 random reassignments of intact tasks (27 tasks, each category-fluency category counted as a task), which preserve task-related covariance; (c) partitions by test (18 tests, with Digit Span forward and reverse and Trail Making A and B counted separately) and by task; and (d) every possible move of a single measure to another domain. Reproducibility was assessed by repeating EGA independently in both halves of 20 random half-splits. Domain-level stability was estimated in 300 nonparametric bootstrap resamples of the residualized scores as the proportion of resamples in which a measure fell in a community whose plurality of other members came from its own domain, so that a domain dividing into stable task-level sub-communities does not lower stability. EGA was also repeated on 35 task-by-domain composites (the mean of each task's measures within each domain) and with the number of communities constrained to five.

Measure-to-domain discrimination. Each measure was correlated with the mean of the remaining measures of each domain. In a stricter leave-one-test-out version, all measures from the same test (for example, all Logical Memory or all Picture Description measures) were excluded from every domain composite, and correlations were computed both zero-order and after partialling out a global composite of all other-test measures. This version cannot evaluate EF or most EM measures, because EF is drawn almost entirely from category fluency and EM largely from the BAVLT.

Multitrait–multimethod model. In the expanded-battery subsample ($n = 1,035$), lexical (LS) and temporal (SF) measures from six discursive recordings (immediate and delayed recall of two stories, Logical Memory forms C and F, and of picture description) were averaged into 12 units. A correlated-uniqueness model specified LS and SF trait factors, each loading on its six units, and freely estimated task-specific residual covariances among the four units of each story or picture task (its lexical and timing units from immediate and delayed recall). Competing models constrained the trait correlation to 1, restricted the task-specific residual covariances to same-trait pairs, or divided LS into story and picture factors. A model with explicit task factors did not converge. Models were estimated with MLR and compared by robust fit indices and BIC.

#### Alternative demographic adjustment and speech-domain associations

AEG adjustment. For comparison with conventional normative practice, parcels were also adjusted for age, education, and gender only (AEG). The stored AEG-adjusted parcels were reproduced ($r = 1.00$) by ordinary least-squares regression of the raw parcels on these terms. AEG adjustment retained variance associated with vocabulary, childhood English exposure, computer use, daily medication use, and race/ethnicity. The EF-, PS-, and EM-referenced full models and the restricted models of main-text Table 2 and Supplementary Table S8 were refitted to the AEG-adjusted parcels, except the merged models with EM as the reference domain (Supplementary Table S14). To identify the predictors responsible for differences between the raw and CCM+ solutions, the raw parcels were also residualized by ordinary least squares on vocabulary alone and on the 13 CCM+ terms other than vocabulary, and the EF- and PS-referenced models were refitted (Supplementary Table S13).

Specific-factor associations. Because latent variances were fixed at 1, specific-factor covariances were correlations. The equality of the PS–SF and PS–LS correlations was tested in the EF- and EM-referenced models with a Wald test (lavTestWald), and their difference was estimated as a defined parameter with a delta-method 95% confidence interval. In a 12-parcel model, SF was divided into discursive speech timing (SFd; one parcel of six Logical Memory recall measures and one of six picture description measures: speech rate, articulation rate, and pause ratio) and brief-response timing (SFb; BAVLT list-learning time per response, backward digit span time per digit, ASR-calibration reading rate, and CPN time per response in one parcel; forward digit span time per digit, Stroop congruent time per response, and Logical Memory read-aloud inter-word interval and speech rate in the other). The 12 parcels were rebuilt from the measure z-scores and adjusted by ordinary least squares on the AEG or CCM+ terms, and the equality of the PS–SFb and PS–SFd correlations was tested as above (Supplementary Table S15).

Conventional-domain contrasts and shared variance. The Wald test was also used to compare the correlation of each conventional domain with LS and with SF under the EF, PS, and EM reference domains in the raw, AEG, and CCM+ solutions (Supplementary Table S16; main-text Table 3). The proportion of the common variance of each LS or SF parcel shared with the conventional domains in the EF-referenced model was computed as $(\lambda g^2 + \lambda s^2 R^2)/(\lambda g^2 + \lambda s^2)$, where $\lambda g$ and $\lambda s$ are the parcel's standardized general- and specific-factor loadings and $R^2$ is the proportion of variance of the LS or SF specific factor explained by the PS and EM specific factors (from the specific-factor correlation matrix); values were averaged over the two parcels of each domain.

Bifactor loadings by model. Standardized general- and specific-factor loadings and the explained common variance (ECV) of the general factor were obtained for the S-1 models with EF, PS, or EM as the reference domain and for a symmetrical bifactor model in which all ten parcels loaded on the general factor and each of the five domains had a specific factor, with all factors orthogonal. Each model was fitted to the raw, AEG-adjusted, and CCM+ parcels with equal unstandardized specific loadings within each parcel pair (Supplementary Table S17).

Age, vocabulary, and pausing. For each discursive recording (picture description and Logical Memory story C, immediate and delayed recall), pause-time proportion was computed as 1 − speech rate/articulation rate, the proportion of response time not spent in phonation. It correlated −0.86 to −0.91 with the pause ratio indicators of SF_1 and SF_2, for which higher values indicate proportionally less pause time. Correlations with age and vocabulary and means in three age groups (18–44, 45–64, and 65+ years) were computed for speech rate, articulation rate, pause-time proportion, and word count (Supplementary Table S18). A pause composite (the mean of the four standardized pause-time proportions) was regressed by ordinary least squares on age; on age with education or with vocabulary; on age with gender, race/ethnicity, and childhood English exposure (L2); and on all of these terms (Supplementary Table S19).

Test–retest reliability. Test–retest correlations of the individual speech and language measures were computed as Pearson correlations of the transformed scores in participants retested with the same test forms. Next-day retests were available for Logical Memory story recall in 930 participants and for picture description and list reading in 99–100 participants; 12-month retests were available for story recall and picture description in 287–302 participants. Correlations ranged from 0.38 to 0.82 at the next-day retest and from 0.34 to 0.72 at 12 months. Next-day values for recall-based lexical measures are likely to be inflated by memory for the earlier response.

### SUPPLEMENTARY TABLES AND FIGURES

#### Supplementary Table S1. Domain and parcel membership

| Domain | Parcel | Battery | Test | Measure | Type |
| --- | --- | --- | --- | --- | --- |
| Executive Function (EF) | EF_1 | Core | Category Fluency | mean semantic cluster size (animals) | Organization |
| | EF_1 | Core | Category Fluency | cluster switches (animals) | Organization |
| | EF_1 | Core | Category Fluency | unique correct responses (animals) | Accuracy |
| | EF_1 | Core | Category Fluency | time per response (animals) | Timing |
| | EF_1 | Core | Category Fluency | mean semantic cluster size (countries) | Organization |
| | EF_1 | Core | Category Fluency | cluster switches (countries) | Organization |
| | EF_1 | Core | Category Fluency | time per response (countries) | Timing |
| | EF_1 | Core | Category Fluency | unique correct responses (countries) | Accuracy |
| | EF_1 | Core | Category Fluency | mean semantic cluster size (fruits) | Organization |
| | EF_1 | Core | Category Fluency | cluster switches (fruits) | Organization |
| | EF_1 | Core | Category Fluency | time per response (fruits) | Timing |
| | EF_1 | Core | Category Fluency | unique correct responses (fruits) | Accuracy |
| | EF_2 | Core | Category Fluency | mean semantic cluster size (vegetables) | Organization |
| | EF_2 | Core | Category Fluency | time per response (vegetables) | Timing |
| | EF_2 | Core | Category Fluency | cluster switches (vegetables) | Organization |
| | EF_2 | Core | Category Fluency | unique correct responses (vegetables) | Accuracy |
| | EF_2 | Core | Category Fluency | mean semantic cluster size (furniture) | Organization |

| Domain | Parcel | Battery | Test | Measure | Type |
| --- | --- | --- | --- | --- | --- |
| | EF_2 | Core | Category Fluency | cluster switches (furniture) | Organization |
| | EF_2 | Core | Category Fluency | time per response (furniture) | Timing |
| | EF_2 | Core | Category Fluency | unique correct responses (furniture) | Accuracy |
| | EF_2 | Core | Category Fluency | mean semantic cluster size (sports) | Organization |
| | EF_2 | Core | Category Fluency | cluster switches (sports) | Organization |
| | EF_2 | Core | Category Fluency | time per response (sports) | Timing |
| | EF_2 | Core | Category Fluency | unique correct responses (sports) | Accuracy |
| | EF_2 | Core | Semantic Stroop | correct responses | Accuracy |
| Processing Speed (PS) | PS_1 | Core | Design Fluency | mean reaction time | Timing |
| | PS_1 | Core | Design Fluency | unique patterns produced | Accuracy |
| | PS_1 | Core | Identical Pictures | mean dwell time | Timing |
| | PS_1 | Core | Identical Pictures | correct responses | Accuracy |
| | PS_1 | Core | Identical Pictures | median reaction time | Timing |
| | PS_1 | Core | Trail Making A | variability of segment durations (MAD) | Timing |
| | PS_1 | Core | Trail Making A | completion time (log) | Timing |
| | PS_1 | Core | Trail Making B | variability of segment durations (MAD) | Timing |
| | PS_1 | Core | Trail Making B | completion time (log) | Timing |
| | PS_1 | 2-DAY | Figure B Drawing copy | pause time during copy | Timing |
| | PS_1 | 2-DAY | Finger Tapping | total taps (left hand) | Timing |
| | PS_1 | 2-DAY | Finger Tapping | total taps (right hand) | Timing |
| | PS_1 | 2-DAY | Simple Reaction Time | mean dwell time | Timing |
| | PS_1 | 2-DAY | Simple Reaction Time | mean reaction time | Timing |
| | PS_1 | 2-DAY | Questionnaire completion | time per response | Timing |
| | PS_2 | Core | Stroop | time per response (incongruent) | Timing |
| | PS_2 | Core | Symbol–Number | mean time per response | Timing |

| Domain | Parcel | Battery | Test | Measure | Type |
| --- | --- | --- | --- | --- | --- |
| | PS_2 | Core | Symbol–Number | median inter-item interval | Timing |
| | PS_2 | Core | Hidden Patterns | mean dwell time | Timing |
| | PS_2 | Core | Hidden Patterns | correct responses | Accuracy |
| | PS_2 | Core | Hidden Patterns | mean reaction time | Timing |
| | PS_2 | Core | Spatial Span | median dwell time | Timing |
| | PS_2 | Core | Spatial Span | median inter-tap interval | Timing |
| | PS_2 | Core | Spatial Span | span-adjusted run time | Timing |
| | PS_2 | 2-DAY | Choice Reaction Time | mean dwell time | Timing |
| | PS_2 | 2-DAY | Choice Reaction Time | minimum stimulus-onset asynchrony reached | Timing |
| | PS_2 | 2-DAY | Choice Reaction Time | mean reaction time | Timing |
| | PS_2 | 2-DAY | Face–Name delayed recall | mean initial response time (all blocks) | Timing |
| | PS_2 | 2-DAY | Face–Name encoding | mean initial response time (all blocks) | Timing |
| | PS_2 | 2-DAY | Mental Rotation | accuracy | Accuracy |
| | PS_2 | 2-DAY | Mental Rotation | mean dwell time | Timing |
| | PS_2 | 2-DAY | Mental Rotation | mean reaction time | Timing |
| Memory (EM) | EM_1 | Core | BAVLT list learning | semantic clustering (log ratio) (trial 5) | Organization |
| | EM_1 | Core | BAVLT list learning | correct responses (trials 1–5) | Accuracy |
| | EM_1 | Core | Digit Span forward | maximum span | Accuracy |
| | EM_1 | Core | BAVLT list learning | forgetting ratio (trial 5) | Accuracy |
| | EM_1 | Core | BAVLT list learning | time per response (trial 5) | Timing |
| | EM_1 | 2-DAY | Figure B Drawing recall | recall score | Accuracy |
| | EM_1 | 2-DAY | BAVLT form F learning | correct responses (C1) | Accuracy |
| | EM_1 | 2-DAY | BAVLT form F delayed recall | correct responses | Accuracy |
| | EM_1 | 2-DAY | BAVLT form F learning | correct responses (C2) | Accuracy |
| | EM_2 | Core | BAVLT delayed recall | delayed forgetting ratio | Accuracy |

| Domain | Parcel | Battery | Test | Measure | Type |
| --- | --- | --- | --- | --- | --- |
| | EM_2 | Core | BAVLT delayed recall | semantic clustering (log ratio) | Organization |
| | EM_2 | Core | BAVLT delayed recall | correct responses | Accuracy |
| | EM_2 | Core | Figure Drawing recall | recall score | Accuracy |
| | EM_2 | Core | Digit Span reverse | maximum span | Accuracy |
| | EM_2 | Core | BAVLT delayed recall | time per response | Timing |
| | EM_2 | 2-DAY | Face–Name delayed recall | correct responses (all blocks) | Accuracy |
| | EM_2 | 2-DAY | Face–Name encoding | correct responses (block 2) | Accuracy |
| | EM_2 | 2-DAY | Face–Name encoding | correct responses (block 4) | Accuracy |
| Lexical-semantic (LS) | LS_1 | Core | Picture Description | Honoré's statistic | Lexical SLM |
| | LS_1 | Core | Picture Description | keyword matches | Lexical SLM |
| | LS_1 | Core | Picture Description | word count | Lexical SLM |
| | LS_1 | Core | Picture Description | word entropy | Lexical SLM |
| | LS_1 | Core | Logical Memory delayed recall | 3-gram overlap with source story | Lexical SLM |
| | LS_1 | Core | Logical Memory delayed recall | Honoré's statistic | Lexical SLM |
| | LS_1 | Core | Logical Memory delayed recall | keyword matches | Lexical SLM |
| | LS_1 | Core | Logical Memory delayed recall | word count | Lexical SLM |
| | LS_1 | Core | Logical Memory delayed recall | word entropy | Lexical SLM |
| | LS_1 | 2-DAY | Logical Memory F immediate recall | 3-gram overlap with source story | Lexical SLM |
| | LS_1 | 2-DAY | Logical Memory F immediate recall | exact keyword matches | Lexical SLM |
| | LS_1 | 2-DAY | Logical Memory F immediate recall | keyword matches | Lexical SLM |
| | LS_1 | 2-DAY | Logical Memory F immediate recall | word count | Lexical SLM |
| | LS_2 | Core | Logical Memory immediate recall | 3-gram overlap with source story | Lexical SLM |
| | LS_2 | Core | Logical Memory immediate recall | Honoré's statistic | Lexical SLM |
| | LS_2 | Core | Logical Memory immediate recall | keyword matches | Lexical SLM |
| | LS_2 | Core | Logical Memory immediate recall | word count | Lexical SLM |

| Domain | Parcel | Battery | Test | Measure | Type |
| --- | --- | --- | --- | --- | --- |
| | LS_2 | Core | Logical Memory immediate recall | word entropy | Lexical SLM |
| | LS_2 | Core | Picture Description delayed recall | Honoré's statistic | Lexical SLM |
| | LS_2 | Core | Picture Description delayed recall | keyword matches | Lexical SLM |
| | LS_2 | Core | Picture Description delayed recall | word count | Lexical SLM |
| | LS_2 | Core | Picture Description delayed recall | word entropy | Lexical SLM |
| | LS_2 | 2-DAY | Logical Memory F delayed recall | 3-gram overlap with source story | Lexical SLM |
| | LS_2 | 2-DAY | Logical Memory F delayed recall | exact keyword matches | Lexical SLM |
| | LS_2 | 2-DAY | Logical Memory F delayed recall | keyword matches | Lexical SLM |
| | LS_2 | 2-DAY | Logical Memory F delayed recall | word count | Lexical SLM |
| Spoken Fluency (SF) | SF_1 | Core | BAVLT list learning | time per response (trial 3) | Timing |
| | SF_1 | Core | Digit Span reverse | mean time per digit | Timing |
| | SF_1 | Core | Logical Memory immediate recall | speech rate | Temporal SLM |
| | SF_1 | Core | Logical Memory immediate recall | articulation rate | Temporal SLM |
| | SF_1 | Core | Picture Description delayed recall | pause ratio | Temporal SLM |
| | SF_1 | Core | Picture Description delayed recall | articulation rate | Temporal SLM |
| | SF_1 | Core | Picture Description delayed recall | speech rate | Temporal SLM |
| | SF_1 | Core | Picture Description | pause ratio | Temporal SLM |
| | SF_1 | Core | Picture Description | articulation rate | Temporal SLM |
| | SF_1 | Core | Picture Description | speech rate | Temporal SLM |
| | SF_1 | 2-DAY | Logical Memory F immediate recall | median inter-word interval | Temporal SLM |
| | SF_1 | 2-DAY | Logical Memory F immediate recall | pause ratio | Temporal SLM |
| | SF_1 | 2-DAY | Logical Memory F immediate recall | speech rate | Temporal SLM |
| | SF_2 | Core | Stroop | time per response (congruent) | Timing |
| | SF_2 | Core | ASR calibration (reading) | speech rate | Temporal SLM |
| | SF_2 | Core | Continuous Picture Naming | time per response | Timing |

| Domain | Parcel | Battery | Test | Measure | Type |
|---|---|---|---|---|---|
| | SF_2 | Core | Digit Span forward | mean time per digit | Timing |
| | SF_2 | Core | Logical Memory delayed recall | pause ratio | Temporal SLM |
| | SF_2 | Core | Logical Memory delayed recall | speech rate | Temporal SLM |
| | SF_2 | Core | Logical Memory delayed recall | articulation rate | Temporal SLM |
| | SF_2 | Core | Logical Memory immediate recall | pause ratio | Temporal SLM |
| | SF_2 | Core | Logical Memory read-aloud | median inter-word interval | Temporal SLM |
| | SF_2 | Core | Logical Memory read-aloud | speech rate | Temporal SLM |
| | SF_2 | 2-DAY | BAVLT form F delayed recall | time per response | Timing |
| | SF_2 | 2-DAY | BAVLT form F learning | time per response (C1) | Timing |
| | SF_2 | 2-DAY | BAVLT form F learning | time per response (C2) | Timing |
| | SF_2 | 2-DAY | Continuous Picture Naming, form F | time per response | Timing |
| | SF_2 | 2-DAY | Logical Memory F delayed recall | articulation rate | Temporal SLM |
| | SF_2 | 2-DAY | Logical Memory F delayed recall | pause ratio | Temporal SLM |
| | SF_2 | 2-DAY | Logical Memory F delayed recall | speech rate | Temporal SLM |
| | SF_2 | 2-DAY | Logical Memory F delayed recall | median inter-word interval | Temporal SLM |

*S1. Mapping of the 92 core CCAB measures and 40 additional 2-DAY measures to ten matched parcels. Domain abbreviations follow the main text. Higher transformed scores indicate better performance.*

#### Supplementary Figure S1. Age and vocabulary associations

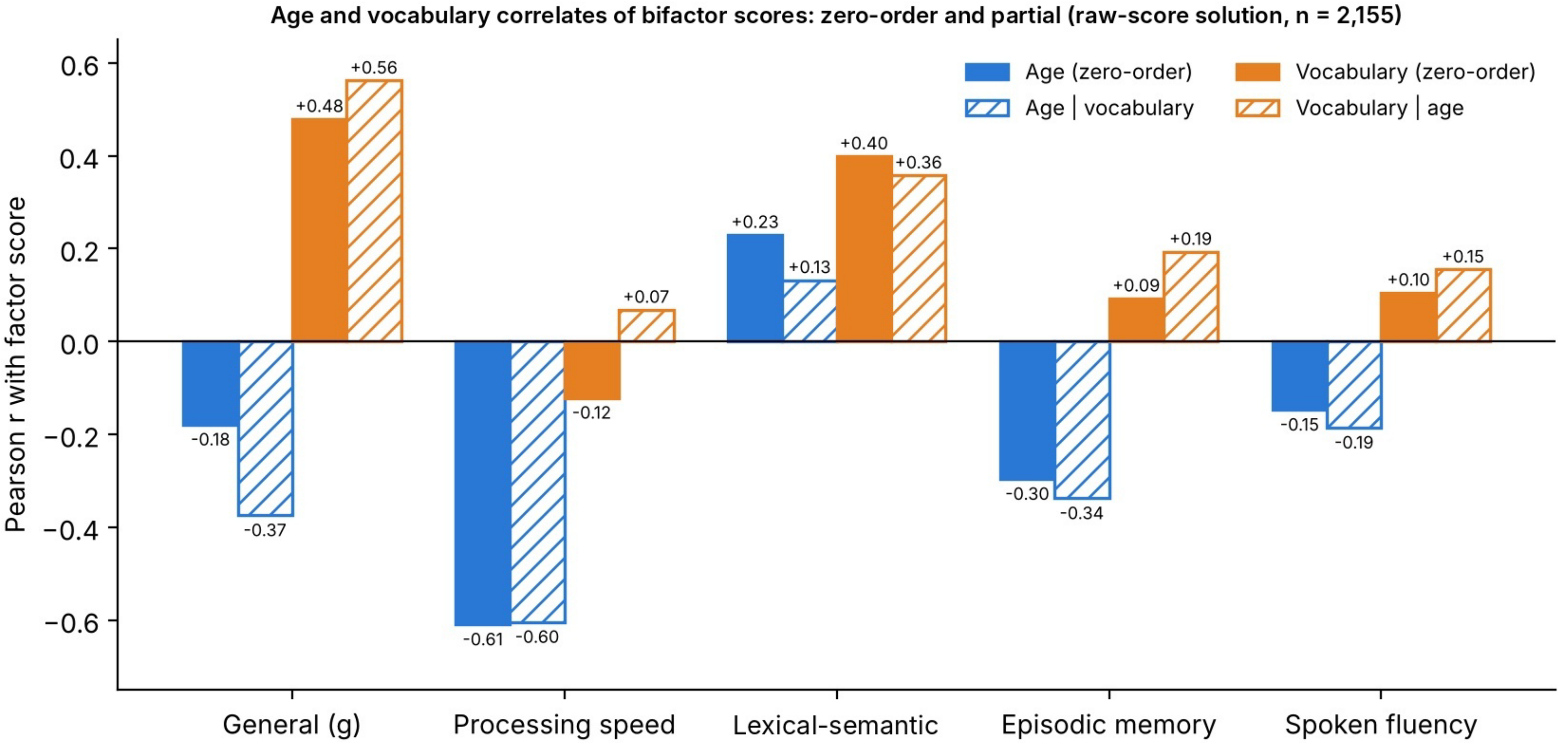



*S1. Zero-order and partial correlations of age and vocabulary with raw-score factor scores (regression-method estimates; n = 2,155, two participants lacked vocabulary scores). These correlations differ from the conditional latent regression coefficients in Supplementary Table S20.*

#### Supplementary Table S2. Full sample and enrollment-cohort model fit

| Index | Raw full (n=2,157) | Raw Group 1 (n=1,038) | Raw Group 2 (n=1,119) | CCM+ full (n=2,157) | CCM+ Group 1 (n=1,038) | CCM+ Group 2 (n=1,119) |
| --- | --- | --- | --- | --- | --- | --- |
| Scaled $\chi^2$ (df=25) | 153.10 | 95.10 | 64.40 | 104.70 | 72.20 | 68.00 |
| Robust CFI | 0.990 | 0.990 | 0.994 | 0.991 | 0.989 | 0.991 |
| Robust TLI | 0.982 | 0.981 | 0.989 | 0.984 | 0.981 | 0.983 |
| Robust RMSEA | 0.052 | 0.054 | 0.040 | 0.041 | 0.044 | 0.042 |
| RMSEA 90% CI | [0.045, 0.060] | [0.043, 0.066] | [0.028, 0.053] | [0.034, 0.049] | [0.033, 0.057] | [0.030, 0.054] |
| SRMR | 0.019 | 0.021 | 0.018 | 0.018 | 0.021 | 0.019 |

*S2. Independent models in the full sample and the two enrollment cohorts. Raw and CCM+-adjusted fits use the common ten-parcel structure.*

#### Supplementary Table S3. Independent subgroup fits

| Stratum | n | CFI (raw) | RMSEA (raw) | CFI (CCM+) | RMSEA (CCM+) | SRMR (CCM+) | $\varphi$ (g) | $\varphi$ (specific) | Max $\lvert\Delta\lambda\rvert$ |
|---|---|---|---|---|---|---|---|---|---|
| Gender: Female | 1,234 | 0.990 | 0.051 | 0.992 | 0.037 | 0.019 | 0.998 | 1.000 | 0.05 |
| Gender: Male | 923 | 0.990 | 0.051 | 0.991 | 0.043 | 0.023 | 0.998 | 1.000 | 0.06 |
| Age: 18–44 | 788 | 0.995 | 0.035 | 0.994 | 0.033 | 0.020 | 0.993 | 1.000 | 0.09 |
| Age: 45–64 | 727 | 0.993 | 0.040 | 0.994 | 0.033 | 0.020 | 0.998 | 1.000 | 0.06 |
| Age: 65+ | 642 | 0.992 | 0.047 | 0.985 | 0.054 | 0.026 | 0.996 | 1.000 | 0.10 |
| Education: No bachelor's | 975 | 0.990 | 0.051 | 0.993 | 0.037 | 0.022 | 0.999 | 1.000 | 0.05 |
| Education: Bachelor's | 619 | 0.990 | 0.053 | 0.990 | 0.042 | 0.024 | 0.998 | 0.999 | 0.07 |
| Education: Graduate degree | 563 | 0.987 | 0.059 | 0.990 | 0.044 | 0.023 | 0.997 | 0.999 | 0.09 |
| Race/ethnicity: NH White | 705 | 0.981 | 0.069 | 0.980 | 0.061 | 0.029 | 0.998 | 1.000 | 0.07 |
| Race/ethnicity: NH Black | 467 | 0.998 | 0.025 | 0.998 | 0.020 | 0.021 | 0.994 | 0.999 | 0.12 |
| Race/ethnicity: NH Asian | 386 | 0.993 | 0.045 | 0.990 | 0.043 | 0.028 | 0.996 | 0.999 | 0.10 |
| Race/ethnicity: Hispanic | 363 | 0.995 | 0.035 | 0.995 | 0.031 | 0.024 | 0.998 | 0.999 | 0.10 |
| Race/ethnicity: NH Other | 236 | 0.998 | 0.022 | 1.000 | 0.006 | 0.031 | 0.998 | 1.000 | 0.06 |
| Childhood English exposure: English spoken at home | 1,861 | 0.991 | 0.049 | 0.992 | 0.039 | 0.019 | 1.000 | 1.000 | 0.02 |
| Childhood English exposure: English not spoken at home | 296 | 0.986 | 0.060 | 0.987 | 0.048 | 0.031 | 0.994 | 0.998 | 0.13 |

*S3. Fit and loading congruence within demographic strata. $\varphi$ is Tucker congruence with full-sample residualized loadings; max $|\Delta\lambda|$ is the largest standardized loading difference.*

#### Supplementary Table S4. Multigroup measurement invariance

| Stratification (groups) | Scale | Configural $\chi^2$ (df) | Metric $\Delta\chi^2$ ($\Delta$df), p | Metric $\Delta$CFI | Metric $\Delta$RMSEA | Scalar $\Delta\chi^2$ ($\Delta$df), p | Scalar $\Delta$CFI | Scalar $\Delta$RMSEA |
|---|---|---|---|---|---|---|---|---|
| Enrollment cohort (2) | Raw | 158.7 (50) | 33.5 (9), $1.1 \times 10^{-4}$ | −0.002 | +0.001 | 145.6 (5), $1.2 \times 10^{-29}$ | −0.010 | +0.016 |
| | CCM+ | 140.1 (50) | 14.4 (9), .110 | −0.001 | −0.002 | 58.7 (5), $2.2 \times 10^{-11}$ | −0.005 | +0.007 |
| Gender (2) | Raw | 176.4 (50) | 14.6 (9), .104 | 0.000 | −0.003 | 24.7 (5), $1.6 \times 10^{-4}$ | −0.001 | +0.001 |
| | CCM+ | 125.6 (50) | 17.1 (9), .048 | −0.001 | −0.001 | 18.6 (5), .002 | −0.001 | +0.001 |
| Age (3) | Raw | 154.3 (75) | 48.8 (18), $1.1 \times 10^{-4}$ | −0.002 | +0.002 | 172.4 (10), $8.7 \times 10^{-32}$ | −0.011 | +0.019 |
| | CCM+ | 155.0 (75) | 39.0 (18), .003 | −0.002 | 0.000 | 49.4 (10), $3.5 \times 10^{-7}$ | −0.004 | +0.004 |
| Education (3) | Raw | 215.1 (75) | 20.8 (18), .287 | 0.000 | −0.005 | 37.5 (10), $4.5 \times 10^{-5}$ | −0.002 | +0.001 |
| | CCM+ | 153.8 (75) | 18.6 (18), .414 | 0.000 | −0.004 | 14.9 (10), .135 | −0.001 | −0.001 |

| Stratification (groups) | Scale | Configural $\chi^2$ (df) | Metric $\Delta\chi^2$ ($\Delta$df), p | Metric $\Delta$CFI | Metric $\Delta$RMSEA | Scalar $\Delta\chi^2$ ($\Delta$df), p | Scalar $\Delta$CFI | Scalar $\Delta$RMSEA |
|---|---|---|---|---|---|---|---|---|
| Race/ethnicity (5) | Raw | 238.2 (125) | 40.1 (36), .292 | 0.000 | −0.005 | 132.2 (20), $1.5 \times 10^{-18}$ | −0.008 | +0.013 |
| | CCM+ | 214.1 (125) | 34.1 (36), .558 | 0.000 | −0.005 | 2.6 (20), 1.000 | +0.002 | −0.005 |
| Childhood English exposure (2) | Raw | 174.1 (50) | 7.8 (9), .555 | 0.000 | −0.004 | 67.9 (5), $2.8 \times 10^{-13}$ | −0.004 | +0.008 |
| | CCM+ | 129.4 (50) | 12.3 (9), .195 | 0.000 | −0.002 | 9.2 (5), .102 | 0.000 | −0.001 |

*S4. Configural, metric, and scalar comparisons for raw and CCM+-adjusted parcels. Improvements in scalar criteria after demographic adjustment are partly expected because between-group mean differences associated with correction variables are explicitly removed.*

#### Supplementary Table S5. Expanded-indicator model fit

| Index | Raw (n=2,157) | CCM+ (n=2,157) | Raw, expanded (n=1,035) | CCM+, expanded (n=1,035) |
|---|---|---|---|---|
| Scaled $\chi^2$ (df=25) | 153.10 | 104.70 | 127.10 | 108.90 |
| Robust CFI | 0.990 | 0.991 | 0.987 | 0.984 |
| Robust TLI | 0.982 | 0.984 | 0.977 | 0.970 |
| Robust RMSEA | 0.052 | 0.041 | 0.065 | 0.059 |
| RMSEA 90% CI | [0.045, 0.060] | [0.034, 0.049] | [0.055, 0.077] | [0.049, 0.071] |
| SRMR | 0.019 | 0.018 | 0.021 | 0.023 |

*S5. Core and 132-measure expanded-indicator models. Expanded data were available in 1,035 Group 1 participants; they are not an external replication sample.*

### Supplementary Figures S2A–S2B. Expanded-indicator solutions

**Figure S2A. Bifactor CFA, expanded battery (132 measures), unregressed, n = 1,035: robust CFI = 0.987, RMSEA = 0.065, SRMR = 0.021**

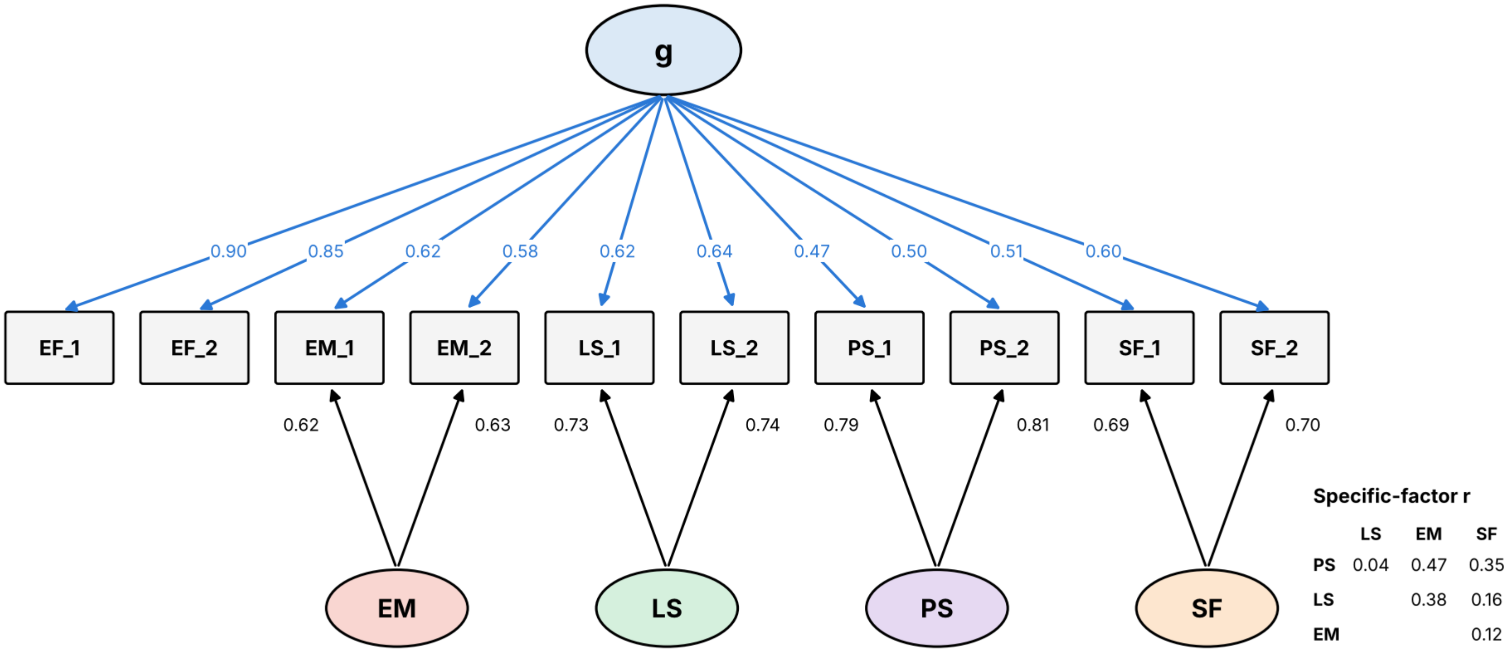



**Specific-factor r**

| | LS | EM | SF |
|---|---|---|---|
| **PS** | 0.04 | 0.47 | 0.35 |
| **LS** | | 0.38 | 0.16 |
| **EM** | | | 0.12 |

Standardized loadings (g in blue; specific factors in black). EF parcels load on g only; the two loadings on each specific factor are constrained equal; specific factors are correlated (table).

*S2A. Expanded-battery model estimated from raw parcels (n = 1,035). Specific factors and general-factor paths follow the primary parameterization; unstandardized specific-factor loadings were constrained equal within each parcel pair.*

**Figure S2B. Bifactor CFA, expanded battery (132 measures), CCM+ residualized, n = 1,035: robust CFI = 0.984, RMSEA = 0.059, SRMR = 0.023**

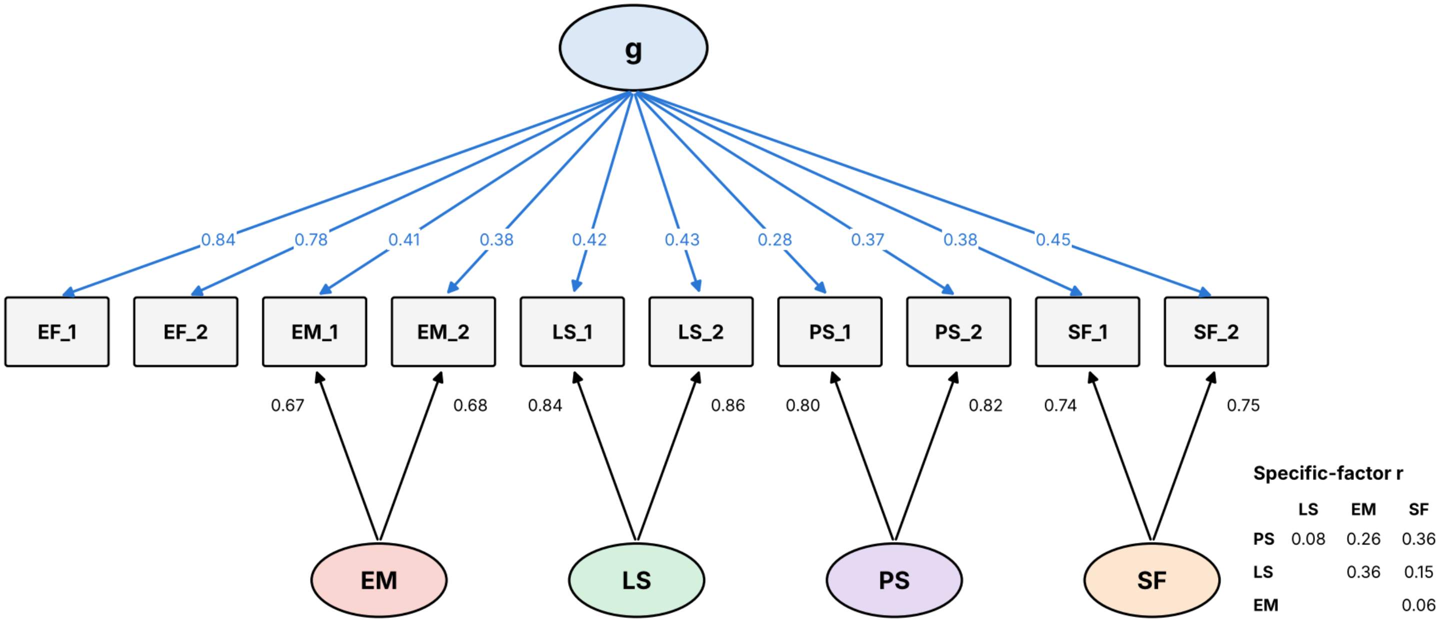


**Specific-factor r**

| | LS | EM | SF |
|---|---|---|---|
| **PS** | 0.08 | 0.26 | 0.36 |
| **LS** | | 0.36 | 0.15 |
| **EM** | | | 0.06 |

Standardized loadings (g in blue; specific factors in black). EF parcels load on g only; the two loadings on each specific factor are constrained equal; specific factors are correlated (table).

*S2B. Expanded-battery model after demographic residualization (n = 1,035), with unstandardized specific-factor loadings constrained equal within each parcel pair. Robust CFI = 0.984, RMSEA = 0.059, SRMR = 0.023.*

#### Supplementary Table S6. Model-based reliability and dimensionality

| Index | Raw (Full, n=2,157) | CCM+ (Full, n=2,157) | Raw (expanded, n=1,035) | CCM+ (expanded, n=1,035) |
|---|---|---|---|---|
| ECV (general) | 0.45 | 0.33 | 0.50 | 0.35 |
| PUC | 0.91 | 0.91 | 0.91 | 0.91 |
| ω (total) | 0.96 | 0.92 | 0.97 | 0.94 |
| ωH (general) | 0.66 | 0.50 | 0.71 | 0.55 |
| H (general) | 0.91 | 0.85 | 0.92 | 0.85 |
| ωHS — PS | 0.68 | 0.72 | 0.69 | 0.75 |
| ωHS — EM | 0.55 | 0.65 | 0.45 | 0.56 |
| ωHS — LS | 0.63 | 0.79 | 0.56 | 0.76 |

| Index | Raw (Full, n=2,157) | CCM+ (Full, n=2,157) | Raw (expanded, n=1,035) | CCM+ (expanded, n=1,035) |
|---|---|---|---|---|
| ωHS — SF | 0.53 | 0.62 | 0.54 | 0.64 |
| H — PS | 0.77 | 0.77 | 0.78 | 0.80 |
| H — EM | 0.64 | 0.69 | 0.57 | 0.62 |
| H — LS | 0.75 | 0.84 | 0.71 | 0.84 |
| H — SF | 0.62 | 0.67 | 0.65 | 0.71 |

*S6. ECV, ω, ωH, ωHS, and H are descriptive because of correlated S-1 specific factors and two parcels per specific factor. PUC = 0.91 follows from the ten-parcel architecture.*

#### Supplementary Table S7. Raw and residualized restricted-model fit

| Model | Raw CFI | Raw RMSEA | CCM+ CFI | CCM+ RMSEA | CCM+ SRMR |
|---|---|---|---|---|---|
| Full g + PS, LS, EM, SF | 0.990 | 0.052 | 0.991 | 0.041 | 0.018 |
| LS + EM | 0.913 | 0.146 | 0.897 | 0.130 | 0.075 |
| SF + PS | 0.934 | 0.128 | 0.910 | 0.121 | 0.066 |
| LS + SF | 0.926 | 0.135 | 0.895 | 0.130 | 0.076 |
| Without LS specific factor | 0.869 | 0.176 | 0.846 | 0.156 | 0.114 |
| Without SF specific factor | 0.923 | 0.135 | 0.882 | 0.136 | 0.069 |
| Without LS or SF specific factors | 0.779 | 0.218 | 0.726 | 0.197 | 0.149 |

*S7. Absolute fit under the six speech-specific restrictions, including raw-score comparisons not presented in the main text.*

#### Supplementary Table S8. Reference-domain and symmetrical-model sensitivities

| Reference domain / model | CCM+ CFI | CCM+ RMSEA | CCM+ SRMR | CCM+ ΔBIC | CCM+ scaled $\Delta\chi^2$ (df) | Raw CFI | Raw ΔBIC |
|---|---|---|---|---|---|---|---|
| EF reference (primary model) | | | | | | | |
| Full model | 0.991 | 0.041 | 0.019 | — | — | 0.990 | — |
| LS + EM merged | 0.897 | 0.130 | 0.075 | +904 | 800 (3) | 0.913 | +1,127 |
| SF + PS merged | 0.910 | 0.121 | 0.066 | +776 | 642 (3) | 0.934 | +821 |
| LS + SF merged | 0.895 | 0.130 | 0.076 | +914 | 841 (3) | 0.926 | +936 |
| No LS specific factor | 0.846 | 0.156 | 0.114 | +1,398 | 1,031 (4) | 0.869 | +1,768 |
| No SF specific factor | 0.882 | 0.136 | 0.069 | +1,017 | 840 (4) | 0.923 | +967 |
| No LS or SF specific factors | 0.726 | 0.197 | 0.149 | +2,550 | 2,043 (7) | 0.779 | +3,084 |
| PS reference (EF specific factor added) | | | | | | | |

| Reference domain / model | CCM+ CFI | CCM+ RMSEA | CCM+ SRMR | CCM+ ΔBIC | CCM+ scaled $\Delta\chi^2$ (df) | Raw CFI | Raw ΔBIC |
|---|---|---|---|---|---|---|---|
| Full model | 0.994 | 0.033 | 0.019 | — | — | 0.994 | — |
| LS + EM merged | 0.903 | 0.126 | 0.071 | +874 | 782 (3) | 0.930 | +933 |
| LS + SF merged | 0.918 | 0.116 | 0.060 | +729 | 681 (3) | 0.939 | +801 |
| LS + EF merged | 0.880 | 0.140 | 0.076 | +1,103 | 796 (3) | 0.916 | +1,141 |
| SF + EF merged | 0.911 | 0.120 | 0.066 | +792 | 657 (3) | 0.936 | +841 |
| No LS specific factor | 0.796 | 0.179 | 0.138 | +1,919 | 1,721 (4) | 0.764 | +3,392 |
| No SF specific factor | 0.887 | 0.133 | 0.089 | +1,025 | 866 (4) | 0.900 | +1,364 |
| No LS or SF specific factors | 0.688 | 0.211 | 0.160 | +2,959 | 2,690 (7) | 0.681 | +4,604 |
| EM reference (EF specific factor added) | | | | | | | |
| Full model | 0.992 | 0.038 | 0.020 | — | — | 0.989 | — |
| SF + PS merged | 0.880 | 0.140 | 0.067 | +1,077 | 920 (3) | 0.873 | +1,702 |
| LS + SF merged | 0.890 | 0.133 | 0.077 | +976 | 859 (3) | 0.916 | +1,071 |
| LS + EF merged | 0.897 | 0.130 | 0.075 | +914 | 779 (3) | 0.912 | +1,123 |
| SF + EF merged | 0.892 | 0.132 | 0.064 | +957 | 682 (3) | 0.918 | +1,023 |
| No LS specific factor | 0.871 | 0.142 | 0.108 | +1,162 | 1,016 (4) | 0.863 | +1,846 |
| No SF specific factor | 0.885 | 0.134 | 0.074 | +1,017 | 911 (4) | 0.911 | +1,142 |
| No LS or SF specific factors | 0.744 | 0.191 | 0.149 | +2,382 | 2,132 (7) | 0.768 | +3,247 |
| Symmetrical bifactor: g + five specific factors (ΔBIC relative to the EF-referenced full model) | | | | | | | |
| Orthogonal specific factors | 0.982 | 0.052 | 0.037 | +49 | — | 0.972 | +232 |
| Correlated specific factors (improper) | 0.998 | 0.020 | 0.012 | -41 | — | 0.997 | -60 |

*S8. Sensitivity of model restrictions to EF, PS, or EM reference domains. The correlated symmetrical bifactor solution was improper and should not be interpreted by its fit indices. BIC comparisons are within each reference-model block, except where identified otherwise. SRMR values for the alternative reference-domain and restricted models are from refits without a mean structure; the same refit of the primary model gave SRMR = 0.019, versus 0.018 with full-information estimation (Supplementary Table S2).*

#### Supplementary Table S9. Network validation of domain assignments

| Statistic | Raw | Residualized |
|---|---|---|
| **A. Measure-level network (92 core measures)** | | |
| EGA communities | 8 | 9 |
| Communities containing measures from a single domain (measures) | 6 of 8 (59) | 8 of 9 (76) |
| ARI, communities vs. assigned domains | 0.62 | 0.67 |
| ARI, communities vs. assigned parcels | 0.39 | 0.43 |

| Statistic | Raw | Residualized |
| --- | --- | --- |
| Modularity Q: assigned five-domain partition | 0.58 | 0.63 |
| Q: EGA communities | 0.61 | 0.67 |
| Q: partition by test (18 tests) / by task (27 tasks) | 0.53 / 0.42 | 0.57 / 0.43 |
| Q: maximum of 2,000 random measure reassignments | 0.08 | 0.10 |
| Q: maximum (mean) of 2,000 random task reassignments | 0.45 (0.33) | 0.48 (0.35) |
| Mean within- minus between-domain r: assigned (random maximum) | 0.167 (0.027) | 0.157 (0.024) |
| Measures for which every single-measure move lowered Q | 88 of 92 | 87 of 92 |
| Split-half: communities per half, mean [range] | 8.3 [7–10] | 8.3 [7–9] |
| Split-half: ARI between halves, mean [range] | 0.83 [0.75–0.97] | 0.92 [0.80–1.00] |
| Split-half: ARI with assigned domains, mean | 0.65 | 0.67 |
| Bootstrap domain-level stability: EF / PS / EM / LS / SF | — | 0.96 / 0.91 / 0.77 / 1.00 / 0.68 |
| Measures with bootstrap stability < 0.75 | — | 17 (Table S10B) |
| **B. Task-by-domain composites (35 units)** | | |
| EGA communities | 7 | 7 |
| ARI with assigned domains / with source tests | 0.61 / 0.30 | 0.50 / 0.38 |
| Q: assigned domains / partition by test | 0.46 / 0.27 | 0.47 / 0.30 |
| Q: maximum of 2,000 random reassignments | 0.13 | 0.15 |
| Split-half: ARI between halves, mean (30 splits) | 0.81 | 0.82 |
| **C. EGA constrained to five communities** | | |
| ARI with assigned domains (walktrap; Louvain and spectral) | 0.56 (0.56) | 0.52 (0.49–0.56) |
| Q: best data-derived five-community partition (assigned domains) | 0.59 (0.58) | 0.63 (0.63) |
| Split-half: ARI between halves, mean (20 splits) | — | 0.68 |

*S9. Network validation of the assignment of measures to domains. ARI = adjusted Rand index; Q = weighted modularity of the regularized partial-correlation network. All permutation $p < .001$ (no random reassignment equaled the assigned partition; $p = 1/2,001$). Bootstrap stability was computed for residualized scores only. Constrained to five communities, the network separated category fluency, story and picture lexical measures and discursive speech timing, and combined memory, speed, and brief-response timing in one community.*

#### Supplementary Table S10. Measure-to-domain discrimination

| Domain (measures) | Leave-one-out, raw | Leave-one-out, CCM+ | Leave-one-test-out, raw | Leave-one-test-out, CCM+ | Leave-one-test-out partial, raw | Leave-one-test-out partial, CCM+ | Bootstrap stability (CCM+) |
| --- | --- | --- | --- | --- | --- | --- | --- |
| EF (25) | 22 | 22 | 0 | 0 | 5 | 3 | 0.96 |
| PS (18) | 18 | 18 | 18 | 18 | 18 | 18 | 0.91 |

| Domain (measures) | Leave-one-out, raw | Leave-one-out, CCM+ | Leave-one-test-out, raw | Leave-one-test-out, CCM+ | Leave-one-test-out partial, raw | Leave-one-test-out partial, CCM+ | Bootstrap stability (CCM+) |
|---|---|---|---|---|---|---|---|
| EM (11) | 10 | 10 | 2 | 5 | 5 | 8 | 0.77 |
| LS (18) | 18 | 18 | 17 | 15 | 18 | 16 | 1.00 |
| SF (20) | 15 | 16 | 16 | 20 | 15 | 19 | 0.68 |
| All (92) | 83 | 84 | 53 | 58 | 61 | 64 | 0.88 |
| Mean r: own vs. best other domain | 0.54 vs 0.35 | 0.47 vs 0.24 | 0.37 vs 0.34 | 0.26 vs 0.23 | 0.21 vs 0.10 | 0.16 vs 0.06 | |

*S10A. Number of measures correlating more strongly with the remainder of their assigned domain than with any other domain. Leave-one-out composites exclude only the measure itself; leave-one-test-out composites exclude every measure from the same test, and the partial version also controls a global composite of all other-test measures. EF and most EM measures cannot be evaluated by the leave-one-test-out version because their domains are drawn largely from one test (category fluency; BAVLT). Bootstrap stability is the mean domain-level stability (Table S9).*

| Measure | Domain | Raw: r own / best other (domain) | CCM+: r own / best other (domain) | Bootstrap stability |
|---|---|---|---|---|
| Semantic Stroop: correct responses | EF | 0.30 / 0.41 (LS) | 0.09 / 0.20 (PS) | 0.01 |
| Category Fluency: mean semantic cluster size (animals) | EF | 0.19 / 0.20 (LS) | 0.13 / 0.13 (EM) | 1.00 |
| Category Fluency: mean semantic cluster size (sports) | EF | 0.10 / 0.14 (LS) | 0.09 / 0.12 (LS) | 1.00 |
| Stroop: time per response (incongruent) | PS | 0.56 / 0.38 (own) | 0.37 / 0.29 (own) | 0.37 |
| Spatial Span: median inter-tap interval | PS | 0.63 / 0.34 (own) | 0.47 / 0.30 (own) | 0.40 |
| Spatial Span: span-adjusted run time | PS | 0.53 / 0.36 (own) | 0.32 / 0.20 (own) | 0.72 |
| Figure Drawing recall: recall score | EM | 0.40 / 0.46 (PS) | 0.27 / 0.29 (LS) | 0.40 |
| Digit Span forward: maximum span | EM | 0.29 / 0.23 (own) | 0.23 / 0.17 (own) | 0.43 |
| Digit Span reverse: maximum span | EM | 0.30 / 0.23 (own) | 0.26 / 0.19 (own) | 0.43 |
| BAVLT delayed recall: time per response | EM | 0.41 / 0.36 (own) | 0.31 / 0.28 (own) | 0.59 |
| BAVLT list learning: time per response (trial 5) | EM | 0.43 / 0.38 (own) | 0.34 / 0.30 (own) | 0.59 |
| BAVLT list learning: time per response (trial 3) | SF | 0.36 / 0.30 (own) | 0.29 / 0.22 (own) | 0.19 |
| ASR calibration (reading): speech rate | SF | 0.36 / 0.22 (own) | 0.33 / 0.21 (own) | 0.20 |
| Continuous Picture Naming: time per response | SF | 0.55 / 0.46 (own) | 0.46 / 0.40 (own) | 0.20 |
| Digit Span forward: mean time per digit | SF | 0.42 / 0.28 (own) | 0.36 / 0.21 (own) | 0.20 |
| Digit Span reverse: mean time per digit | SF | 0.33 / 0.20 (own) | 0.36 / 0.23 (own) | 0.20 |
| Stroop: time per response (congruent) | SF | 0.24 / 0.24 (PS) | 0.27 / 0.29 (PS) | 0.20 |
| Logical Memory read-aloud: median inter-word interval | SF | 0.36 / 0.34 (own) | 0.26 / 0.15 (own) | 0.21 |

| Measure | Domain | Raw: r own / best other (domain) | CCM+: r own / best other (domain) | Bootstrap stability |
| --- | --- | --- | --- | --- |
| Logical Memory read-aloud: speech rate | SF | 0.57 / 0.50 (own) | 0.47 / 0.26 (own) | 0.21 |
| Logical Memory delayed recall: pause ratio | SF | 0.50 / 0.58 (LS) | 0.46 / 0.47 (LS) | 1.00 |
| Logical Memory immediate recall: pause ratio | SF | 0.46 / 0.55 (LS) | 0.41 / 0.44 (LS) | 1.00 |
| Picture Description delayed recall: pause ratio | SF | 0.43 / 0.48 (LS) | 0.41 / 0.37 (own) | 1.00 |
| Picture Description: pause ratio | SF | 0.40 / 0.51 (LS) | 0.36 / 0.38 (LS) | 1.00 |

*S10B. Measures that correlated more strongly with another domain (leave-one-out) or had domain-level bootstrap stability below 0.75. ‘Own’ = the assigned domain had the highest correlation. Low stability was concentrated in brief-response timing measures from non-narrative tasks, which formed a community with short-term memory and speed measures; all 12 discursive speech-timing measures had stability of 1.00. The four pause ratios correlated slightly more with LS than with SF on leave-one-out composites, but moving them to LS lowered modularity and did not improve CFA fit.*

#### Supplementary Table S11. Multitrait–multimethod model of the discursive speech measures (expanded battery)

| Model / parameter | Raw CFI | Raw RMSEA | Raw SRMR | Raw ΔBIC | CCM+ CFI | CCM+ RMSEA | CCM+ SRMR | CCM+ ΔBIC |
| --- | --- | --- | --- | --- | --- | --- | --- | --- |
| **A. Model comparisons (12 discursive units)** | | | | | | | | |
| LS and SF traits + task-specific residual covariances (primary) | 0.992 | 0.045 | 0.034 | — | 0.993 | 0.037 | 0.029 | — |
| LS = SF (single speech trait) | 0.930 | 0.130 | 0.095 | +541 | 0.938 | 0.109 | 0.114 | +385 |
| Task-specific residuals restricted to same-trait pairs | 0.938 | 0.107 | 0.057 | +414 | 0.929 | 0.102 | 0.061 | +388 |
| LS divided into story and picture factors | 0.989 | 0.052 | 0.039 | +23 | 0.990 | 0.045 | 0.037 | +23 |
| **B. Parameters of the primary model (raw \| CCM+)** | | | | | | | | |
| LS–SF trait correlation [95% CI] | 0.55 [0.48, 0.62] | | | | 0.42 [0.33, 0.51] | | | |
| LS trait loadings (range) | 0.57–0.78 | | | | 0.39–0.70 | | | |
| SF trait loadings (range) | 0.64–0.72 | | | | 0.57–0.69 | | | |
| LS–SF task-specific residual correlations (range) | −0.02 to 0.39 | | | | −0.03 to 0.39 | | | |
| Story–picture LS correlation (split model) [95% CI] | 0.70 [0.65, 0.75] | | | | 0.54 [0.47, 0.61] | | | |
| **C. Network of 55 task-by-domain units (core + 2-DAY)** | | | | | | | | |
| Discursive timing units from all three tasks in one community | Yes | | | | Yes | | | |
| ARI with assigned domains | 0.55 | | | | 0.44 | | | |

*S11. Multitrait–multimethod analysis of lexical (LS) and temporal (SF) speech measures in the expanded-battery subsample (n = 1,035). Units: immediate and delayed recall of Logical Memory forms C and F and of picture description, each scored for lexical content and for timing. ΔBIC is relative to the primary model. Mean residualized correlations among units: LS across the two stories 0.45 and between story and picture 0.31; SF across tasks 0.39–0.41; LS–SF within the same recording 0.32 and across tasks 0.15.*

### Supplementary Figure S3. Network communities and assigned domains

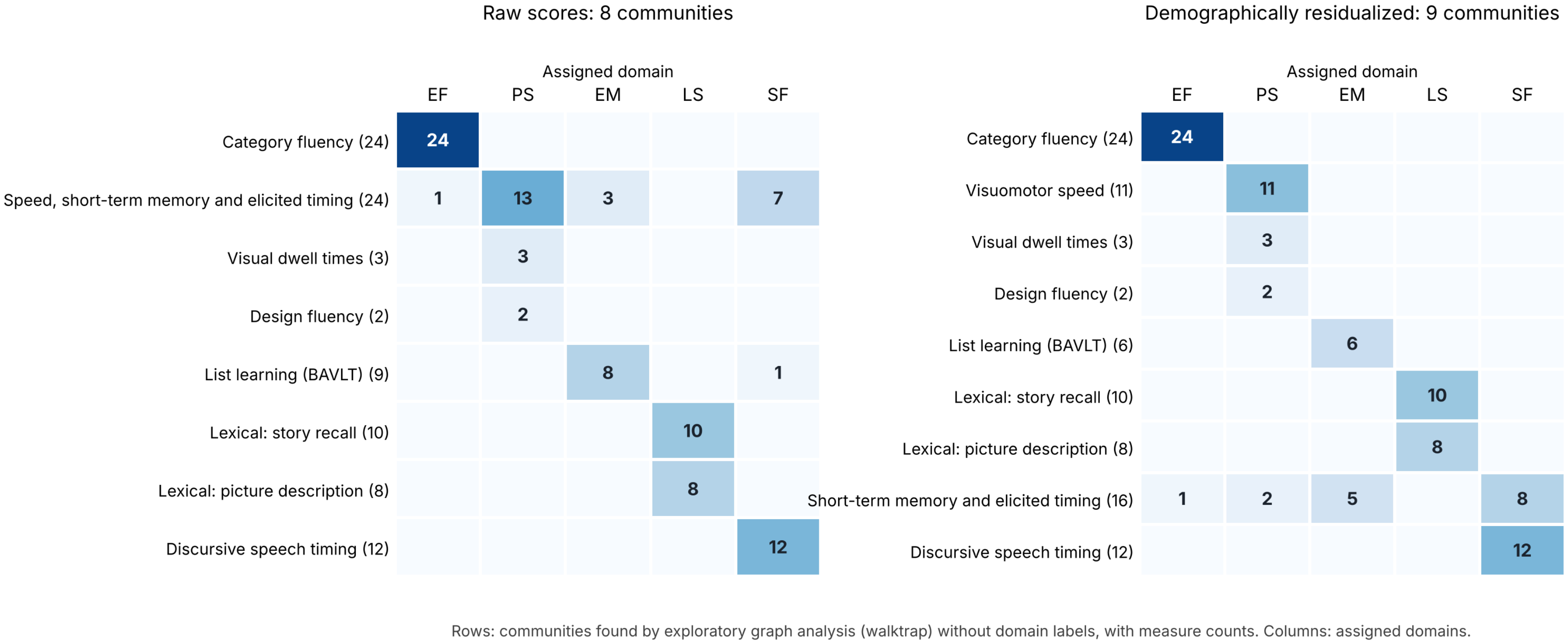



*Supplementary Figure S3. Correspondence between network communities and assigned domains. Rows are the communities identified by exploratory graph analysis of the 92 core measures without domain labels (walktrap), labeled by content with the number of measures; columns are the assigned domains; cells give measure counts. Left, raw scores; right, demographically residualized scores. Eight of the nine residualized communities lie within a single domain; the remaining community combines brief-response timing (SF) with digit span, figure recall and list-learning response times (EM), Stroop and Spatial Span timing (PS) and Semantic Stroop accuracy (EF).*

#### Supplementary Table S12. Sensitivity to recall-score assignment and test weighting

| Analysis | CFI | RMSEA | LS loading | EM loading | LS–EM r | LS–SF r | ΔBIC LS + EM | ΔBIC LS + SF | ΔBIC no LS | ΔBIC SF + PS | ΔBIC no SF |
|---|---|---|---|---|---|---|---|---|---|---|---|
| **Raw parcels** | | | | | | | | | | | |
| Baseline (rebuilt parcels) | 0.989 | 0.054 | 0.78 | 0.68–0.70 | 0.23 | 0.27 | +1,125 | +911 | +1,761 | +834 | +951 |
| Recall-accuracy scores to EM (6) | 0.986 | 0.065 | 0.77 | 0.70–0.71 | 0.54 | 0.25 | +1,261 | +920 | +1,768 | +832 | +946 |
| Story-recall accuracy to EM (4) | 0.989 | 0.056 | 0.77 | 0.70–0.71 | 0.44 | 0.25 | +1,235 | +916 | +1,777 | +828 | +942 |
| Task-balanced parcels | 0.981 | 0.067 | 0.69 | 0.57–0.59 | 0.07 | 0.02 | +324 | +463 | +950 | +646 | +687 |
| **CCM+-adjusted parcels** | | | | | | | | | | | |
| Baseline (rebuilt parcels) | 0.989 | 0.043 | 0.85 | 0.73–0.74 | 0.24 | 0.30 | +900 | +882 | +1,337 | +1,124 | +994 |
| Recall-accuracy scores to EM (6) | 0.985 | 0.054 | 0.83–0.84 | 0.79 | 0.51 | 0.29 | +1,263 | +901 | +1,277 | +787 | +992 |
| Story-recall accuracy to EM (4) | 0.988 | 0.047 | 0.83–0.84 | 0.78–0.79 | 0.42 | 0.29 | +1,275 | +894 | +1,279 | +781 | +989 |
| Task-balanced parcels | 0.975 | 0.062 | 0.79 | 0.63–0.64 | 0.15 | 0.09 | +249 | +243 | +462 | +325 | +401 |

*S12. Sensitivity of the EF-referenced bifactor-(S-1) model to the assignment of recall-accuracy scores and to test weighting within parcels (n = 2,157). All parcels, including the baseline, were rebuilt from the 92 measure z-scores; residualized parcels were obtained by OLS regression on the 14 CCM+ demographic terms, so the baseline differs slightly from the primary solution. Recall-accuracy scores: keyword matches and 3-gram overlap for Logical Memory immediate and delayed recall, and keyword matches for picture description immediate and delayed recall; the story-recall variant moved only the four Logical Memory scores. Task-balanced parcels averaged scores within test before averaging tests with equal weight. Loadings are standardized specific-factor loadings of the two parcels; r = specific-factor correlation. ΔBIC is relative to the full model of the same analysis; positive values favor the full model. All models converged without Heywood cases, and all scaled-shifted difference tests were significant (*$p < 10^{-41}$*).*

#### Supplementary Table S13. Specific-factor correlations by reference domain and demographic adjustment

| Correlation | Raw | AEG | CCM+ | Vocabulary only | CCM+ without vocabulary |
|---|---|---|---|---|---|
| **EF reference (primary model)** | | | | | |
| PS–LS | −0.05 | 0.12 | 0.08 | 0.02 | 0.11 |
| PS–EM | 0.42 | 0.32 | 0.27 | 0.44 | 0.27 |
| PS–SF | 0.36 | 0.37 | 0.39 | 0.38 | 0.41 |
| LS–EM | 0.23 | 0.28 | 0.23 | 0.21 | 0.27 |
| LS–SF | 0.27 | 0.31 | 0.30 | 0.26 | 0.31 |
| EM–SF | 0.22 | 0.20 | 0.20 | 0.22 | 0.21 |
| **PS reference** | | | | | |
| EF–LS | 0.54 | 0.46 | 0.35 | 0.36 | 0.45 |
| EF–EM | 0.43 | 0.39 | 0.31 | 0.32 | 0.36 |
| EF–SF | 0.44 | 0.40 | 0.34 | 0.34 | 0.37 |
| LS–EM | 0.44 | 0.39 | 0.30 | 0.32 | 0.37 |
| LS–SF | 0.47 | 0.42 | 0.37 | 0.36 | 0.40 |
| EM–SF | 0.25 | 0.24 | 0.20 | 0.16 | 0.23 |
| **EM reference** | | | | | |

| Correlation | Raw | AEG | CCM+ | Vocabulary only | CCM+ without vocabulary |
| --- | --- | --- | --- | --- | --- |
| EF–PS | 0.23 | 0.29 | 0.26 | — | — |
| EF–LS | 0.41 | 0.39 | 0.30 | — | — |
| EF–SF | 0.43 | 0.42 | 0.37 | — | — |
| PS–LS | −0.05 | 0.14 | 0.09 | — | — |
| PS–SF | 0.37 | 0.41 | 0.42 | — | — |
| LS–SF | 0.37 | 0.39 | 0.34 | — | — |

*S13. Standardized specific-factor correlations of the S-1 bifactor model under three reference domains and five parcel scalings (n = 2,157). Raw, AEG, and CCM+ solutions used the stored parcels; AEG = adjusted for age, education, and gender. Vocabulary only and CCM+ without vocabulary are raw parcels residualized by ordinary least squares on vocabulary alone or on the 13 other CCM+ terms (EF and PS reference only). Correlations involving the reference domain are not defined because the reference domain has no specific factor.*

#### Supplementary Table S14. AEG-adjusted model fit and restricted-model comparisons

| Model | Robust CFI | Robust RMSEA | SRMR | ΔBIC | Scaled-shifted $\Delta\chi^2$ (df) |
| --- | --- | --- | --- | --- | --- |
| **EF reference (primary model)** | | | | | |
| Full model | 0.993 | 0.041 | 0.019 | — | — |
| LS + EM merged | 0.913 | 0.134 | 0.068 | +971 | 853 (3) |
| SF + PS merged | 0.927 | 0.123 | 0.059 | +795 | 641 (3) |
| LS + SF merged | 0.920 | 0.128 | 0.066 | +885 | 824 (3) |
| No LS specific factor | 0.865 | 0.164 | 0.107 | +1,561 | 1,218 (4) |
| No SF specific factor | 0.912 | 0.132 | 0.062 | +973 | 801 (4) |
| No LS or SF specific factors | 0.774 | 0.202 | 0.134 | +2,684 | 2,248 (7) |
| **PS reference (EF specific factor added)** | | | | | |
| Full model | 0.996 | 0.030 | 0.014 | — | — |
| LS + EM merged | 0.920 | 0.128 | 0.063 | +923 | 844 (3) |
| LS + SF merged | 0.931 | 0.119 | 0.057 | +792 | 762 (3) |
| LS + EF merged | 0.902 | 0.142 | 0.065 | +1,150 | 884 (3) |
| SF + EF merged | 0.929 | 0.121 | 0.058 | +820 | 660 (3) |
| No LS specific factor | 0.825 | 0.187 | 0.133 | +2,110 | 1,931 (4) |
| No SF specific factor | 0.901 | 0.140 | 0.087 | +1,158 | 971 (4) |
| No LS or SF specific factors | 0.739 | 0.217 | 0.151 | +3,163 | 2,947 (7) |
| **EM reference (EF specific factor added)** | | | | | |
| Full model | 0.991 | 0.044 | 0.023 | — | — |
| No LS specific factor | 0.883 | 0.152 | 0.107 | +1,322 | 1,184 (4) |
| No SF specific factor | 0.901 | 0.141 | 0.062 | +1,108 | 994 (4) |
| No LS or SF specific factors | 0.785 | 0.197 | 0.140 | +2,533 | 2,344 (7) |

*S14. Fit of the S-1 bifactor model and of the restricted models after AEG adjustment (age, education, and gender; n = 2,157). Merged factors retained equal loadings within each original parcel pair. ΔBIC is relative to the full model with the same reference domain; positive values favor the full model. All restricted models converged without Heywood cases, and all scaled-shifted difference tests were significant ($p < .001$). With EM as the reference domain, merged models are not shown.*

#### Supplementary Table S15. Processing speed associations with the speech-related factors

| Reference | Adjustment | $r_1$ | $r_2$ | $r_1 - r_2$ (95% CI) | Wald $\chi^2(1)$ | PS–LS |
| --- | --- | --- | --- | --- | --- | --- |

| Reference | Adjustment | $r_1$ | $r_2$ | $r_1 - r_2$ (95% CI) | Wald $\chi^2(1)$ | PS–LS |
|---|---|---|---|---|---|---|
| **10-parcel model: $r_1$ = PS–SF, $r_2$ = PS–LS** | | | | | | |
| EF | Raw | 0.36 | −0.05 | 0.41 (0.35–0.47) | 184.4 | — |
| EF | AEG | 0.37 | 0.12 | 0.25 (0.19–0.32) | 67.2 | — |
| EF | CCM+ | 0.39 | 0.08 | 0.32 (0.25–0.38) | 97.2 | — |
| EM | Raw | 0.37 | −0.05 | 0.42 (0.36–0.48) | 209.2 | — |
| EM | AEG | 0.41 | 0.14 | 0.27 (0.21–0.33) | 82.1 | — |
| EM | CCM+ | 0.42 | 0.09 | 0.33 (0.27–0.39) | 111.6 | — |
| **12-parcel model: $r_1$ = PS–SFb (brief-response timing), $r_2$ = PS–SFd (discursive speech timing)** | | | | | | |
| EF | Raw | 0.45 | 0.18 | 0.27 (0.21–0.34) | 71.2 | −0.05 |
| EF | AEG | 0.46 | 0.18 | 0.28 (0.21–0.35) | 62.3 | 0.13 |
| EF | CCM+ | 0.47 | 0.23 | 0.25 (0.18–0.32) | 46.5 | 0.10 |
| EM | Raw | 0.45 | 0.18 | 0.27 (0.20–0.33) | 67.0 | −0.05 |
| EM | AEG | 0.48 | 0.23 | 0.26 (0.19–0.32) | 57.8 | 0.15 |
| EM | CCM+ | 0.49 | 0.25 | 0.24 (0.17–0.30) | 46.0 | 0.11 |

*S15. Processing speed (PS) correlations with SF and LS (10-parcel model) and with the brief-response (SFb) and discursive (SFd) components of SF (12-parcel model), under EF and EM reference domains ($n = 2,157$). Values are standardized specific-factor correlations; differences were tested with Wald tests of the latent covariances (latent variances fixed at 1), with delta-method 95% confidence intervals; all $p < .001$. SFd comprised 12 speech rate, articulation rate, and pause ratio measures from Logical Memory recall and picture description; SFb comprised eight timing measures from list learning, digit span, Stroop, picture naming, ASR-calibration reading, and Logical Memory read-aloud. 12-parcel parcels were rebuilt from measure z-scores and adjusted by ordinary least squares. 12-parcel model fit, EF reference (robust CFI/RMSEA): Raw 0.988/0.047; AEG 0.989/0.042; CCM+ 0.988/0.039.*

#### Supplementary Table S16. Conventional-domain correlations with LS and SF by reference domain

| Conventional domain | Adjustment | r with LS | r with SF | SF − LS (95% CI) | Wald $\chi^2(1)$ | p |
|---|---|---|---|---|---|---|
| **EF reference (primary model)** | | | | | | |
| PS | Raw | −0.05 | 0.36 | 0.41 (0.35 to 0.47) | 184.4 | < .001 |
| PS | AEG | 0.12 | 0.37 | 0.25 (0.19 to 0.32) | 67.2 | < .001 |
| PS | CCM+ | 0.08 | 0.39 | 0.32 (0.25 to 0.38) | 97.2 | < .001 |
| EM | Raw | 0.23 | 0.22 | 0.00 (−0.07 to 0.06) | 0.0 | .885 |
| EM | AEG | 0.28 | 0.20 | −0.07 (−0.14 to −0.01) | 4.9 | .027 |
| EM | CCM+ | 0.23 | 0.20 | −0.03 (−0.09 to 0.04) | 0.5 | .465 |
| **PS reference** | | | | | | |
| EF | Raw | 0.54 | 0.44 | −0.10 (−0.15 to −0.05) | 16.8 | < .001 |
| EF | AEG | 0.46 | 0.40 | −0.07 (−0.12 to −0.01) | 6.2 | .013 |
| EF | CCM+ | 0.35 | 0.34 | −0.01 (−0.07 to 0.05) | 0.2 | .684 |
| EM | Raw | 0.44 | 0.25 | −0.18 (−0.24 to −0.13) | 40.5 | < .001 |
| EM | AEG | 0.39 | 0.24 | −0.15 (−0.21 to −0.09) | 24.7 | < .001 |
| EM | CCM+ | 0.30 | 0.20 | −0.10 (−0.16 to −0.03) | 9.2 | .002 |
| **EM reference** | | | | | | |
| EF | Raw | 0.41 | 0.43 | 0.02 (−0.04 to 0.07) | 0.4 | .552 |
| EF | AEG | 0.39 | 0.42 | 0.03 (−0.02 to 0.08) | 1.1 | .285 |
| EF | CCM+ | 0.30 | 0.37 | 0.07 (0.01 to 0.13) | 5.6 | .018 |

| Conventional domain | Adjustment | r with LS | r with SF | SF − LS (95% CI) | Wald $\chi^2(1)$ | p |
|---|---|---|---|---|---|---|
| PS | Raw | −0.05 | 0.37 | 0.42 (0.36 to 0.48) | 209.2 | < .001 |
| PS | AEG | 0.14 | 0.41 | 0.27 (0.21 to 0.33) | 82.1 | < .001 |
| PS | CCM+ | 0.09 | 0.42 | 0.33 (0.27 to 0.39) | 111.6 | < .001 |

*S16. Correlations of each conventional domain with the LS and SF specific factors under the EF, PS, and EM reference domains (n = 2,157). Values are standardized specific-factor correlations of the S-1 bifactor model (latent variances fixed at 1). Differences (SF minus LS) were tested with Wald tests of the latent covariances and estimated as defined parameters with delta-method 95% confidence intervals. AEG = adjusted for age, education, and gender. The PS–SF versus PS–LS tests repeat Supplementary Table S15.*

#### Supplementary Table S17. General- and specific-factor loadings by model and demographic adjustment

| Adjustment | Loading | EF | PS | LS | EM | SF | Mean g | ECV | Robust CFI/RMSEA |
|---|---|---|---|---|---|---|---|---|---|
| **EF reference (primary model)** | | | | | | | | | |
| Raw | General | 0.84–0.90 | 0.43–0.49 | 0.54–0.57 | 0.50–0.52 | 0.44–0.53 | 0.50 | 0.452 | 0.990/0.052 |
| | Specific | — | 0.79–0.80 | 0.78 | 0.68–0.70 | 0.66–0.68 | | | |
| AEG | General | 0.83–0.89 | 0.38–0.44 | 0.51–0.53 | 0.44 | 0.41–0.48 | 0.46 | 0.421 | 0.993/0.041 |
| | Specific | — | 0.76 | 0.79 | 0.70–0.71 | 0.68–0.69 | | | |
| CCM+ | General | 0.80–0.86 | 0.31 | 0.35–0.37 | 0.32 | 0.36 | 0.34 | 0.325 | 0.991/0.041 |
| | Specific | — | 0.79 | 0.85–0.86 | 0.72–0.73 | 0.71–0.72 | | | |
| **PS reference** | | | | | | | | | |
| Raw | General | 0.42–0.46 | 0.90–0.93 | 0.22–0.27 | 0.47–0.53 | 0.38–0.52 | 0.41 | 0.393 | 0.994/0.041 |
| | Specific | 0.75–0.76 | — | 0.92 | 0.69–0.70 | 0.70 | | | |
| AEG | General | 0.39–0.43 | 0.83–0.90 | 0.32–0.34 | 0.38–0.42 | 0.36–0.50 | 0.39 | 0.369 | 0.996/0.030 |
| | Specific | 0.75–0.76 | — | 0.88–0.89 | 0.72–0.73 | 0.69–0.70 | | | |
| CCM+ | General | 0.29–0.31 | 0.84–0.86 | 0.18–0.20 | 0.28–0.32 | 0.34–0.44 | 0.29 | 0.307 | 0.994/0.033 |
| | Specific | 0.77 | — | 0.91 | 0.74 | 0.69–0.71 | | | |
| **EM reference** | | | | | | | | | |
| Raw | General | 0.49–0.54 | 0.53–0.56 | 0.45–0.49 | 0.82–0.88 | 0.37–0.44 | 0.48 | 0.428 | 0.989/0.054 |
| | Specific | 0.70–0.71 | 0.73–0.74 | 0.83 | — | 0.71–0.74 | | | |
| AEG | General | 0.43–0.48 | 0.41–0.44 | 0.45–0.47 | 0.81–0.85 | 0.33–0.38 | 0.42 | 0.378 | 0.991/0.044 |
| | Specific | 0.73 | 0.75–0.76 | 0.82–0.83 | — | 0.72–0.75 | | | |
| CCM+ | General | 0.31–0.35 | 0.31–0.33 | 0.31–0.34 | 0.77–0.83 | 0.26–0.29 | 0.31 | 0.290 | 0.992/0.038 |
| | Specific | 0.76 | 0.78–0.79 | 0.87 | — | 0.74–0.76 | | | |
| **Symmetrical bifactor, orthogonal general and specific factors** | | | | | | | | | |
| Raw | General | 0.68–0.73 | 0.56–0.63 | 0.59–0.64 | 0.64–0.65 | 0.57–0.66 | 0.63 | 0.515 | 0.972/0.080 |
| | Specific | 0.51 | 0.70 | 0.73 | 0.56 | 0.55 | | | |
| AEG | General | 0.64–0.69 | 0.52–0.59 | 0.63–0.65 | 0.56–0.57 | 0.55–0.64 | 0.60 | 0.491 | 0.986/0.052 |
| | Specific | 0.55 | 0.67 | 0.70 | 0.61 | 0.56 | | | |
| CCM+ | General | 0.53–0.56 | 0.49 | 0.49–0.52 | 0.46 | 0.58 | 0.52 | 0.380 | 0.982/0.052 |

| Adjustment | Loading | EF | PS | LS | EM | SF | Mean g | ECV | Robust CFI/RMSEA |
|---|---|---|---|---|---|---|---|---|---|
| | Specific | 0.62 | 0.69 | 0.78 | 0.65 | 0.55 | | | |

*S17. Standardized general-factor and specific-factor loadings of the S-1 bifactor models with EF, PS, or EM as the reference domain and of the symmetrical bifactor model with five orthogonal specific factors, fitted to raw, AEG-adjusted, and CCM+ parcels (n = 2,157). Values are ranges across the two parcels of each domain; specific loadings were constrained equal in unstandardized form within each parcel pair. The reference domain has no specific factor (—). Mean g = mean general-factor loading of the eight non-reference parcels (all ten parcels in the symmetrical model). ECV = explained common variance of the general factor. ΔBIC of the symmetrical model relative to the EF-referenced model: raw +232, AEG +51, CCM+ +49. Allowing the five specific factors to correlate produced an improper solution (Supplementary Table S8). All models converged without Heywood cases.*

#### Supplementary Table S18. Age, vocabulary, and speech timing in discursive recordings

| Measure | r with age | r with vocabulary | 18–44 (n = 788) | 45–64 (n = 727) | 65+ (n = 642) |
|---|---|---|---|---|---|
| **Picture description, immediate recall** | | | | | |
| Speech rate (words/s) | −0.05 | 0.26 | 2.48 | 2.40 | 2.42 |
| Articulation rate (words/s) | −0.21 | −0.02 (ns) | 4.62 | 4.37 | 4.22 |
| Pause-time proportion | −0.14 | −0.35 | 0.46 | 0.45 | 0.42 |
| Word count | 0.22 | 0.48 | 207 | 234 | 285 |
| **Picture description, delayed recall** | | | | | |
| Speech rate (words/s) | −0.09 | 0.15 | 2.62 | 2.54 | 2.53 |
| Articulation rate (words/s) | −0.21 | −0.11 | 4.82 | 4.62 | 4.40 |
| Pause-time proportion | −0.12 | −0.32 | 0.45 | 0.45 | 0.42 |
| Word count | 0.08 | 0.46 | 172 | 174 | 190 |
| **Logical Memory story C, immediate recall** | | | | | |
| Speech rate (words/s) | −0.09 | 0.25 | 2.25 | 2.16 | 2.15 |
| Articulation rate (words/s) | −0.22 | −0.01 (ns) | 4.45 | 4.25 | 4.02 |
| Pause-time proportion | −0.09 | −0.33 | 0.49 | 0.49 | 0.46 |
| Word count | 0.01 (ns) | 0.36 | 78 | 75 | 79 |
| **Logical Memory story C, delayed recall** | | | | | |
| Speech rate (words/s) | −0.10 | 0.27 | 2.49 | 2.42 | 2.36 |
| Articulation rate (words/s) | −0.26 | −0.01 (ns) | 4.70 | 4.42 | 4.17 |
| Pause-time proportion | −0.13 | −0.37 | 0.47 | 0.45 | 0.43 |
| Word count | 0.00 (ns) | 0.35 | 82 | 79 | 83 |

*S18. Correlations with age and vocabulary and age-group means of speech timing measures and word count in the four discursive recordings (n = 2,157; vocabulary correlations n = 2,155). Speech rate = words per second of total response time; articulation rate = words per second of phonation time; pause-time proportion = 1 − speech rate/articulation rate. Values are raw scores. (ns) =* $p \geq .05$*; all other correlations* $p < .05$*.*

#### Supplementary Table S19. Age, vocabulary, and the pause composite

| Model | Age $\beta$ | Education $\beta$ | Vocabulary $\beta$ | L2 $\beta$ | $R^2$ |
|---|---|---|---|---|---|
| Age | −0.15 | — | — | — | 0.02 |
| Age + education | −0.10 | −0.30 | — | — | 0.11 |
| Age + vocabulary | −0.03 (ns) | — | −0.41 | — | 0.18 |
| Age + gender, race/ethnicity, L2 | −0.14 | — | — | 0.24 | 0.11 |

| Model | Age β | Education β | Vocabulary β | L2 β | $R^2$ |
|---|---|---|---|---|---|
| Age + education + vocabulary + gender, race/ethnicity, L2 | −0.03 (ns) | −0.17 | −0.32 | 0.12 (ns) | 0.24 |

*S19. Ordinary least-squares coefficients predicting the pause composite (mean of the four standardized pause-time proportions; higher values = more pausing) in participants with complete covariates ($n = 2,154$). The composite, age, education, and vocabulary were standardized; L2 (limited childhood English exposure) is a binary indicator, so its coefficient is a difference in composite standard-deviation units. Models with gender and race/ethnicity included indicators for female gender and for Black, Hispanic, Asian, and other race/ethnicity (White reference), whose coefficients are not shown. — = term not in the model. (ns) = $p \geq .05$; all other coefficients $p < .001$. Zero-order correlations: pause composite with age −0.15 and with vocabulary −0.42; age with vocabulary 0.29.*

#### Supplementary Table S20. Vocabulary regressed on the factors of the raw-score model

| Factor predictor | Vocabulary β |
|---|---|
| EF-referenced g | 0.48 |
| Lexical-semantic (LS) | 0.35 |
| Spoken fluency (SF) | 0.03 |
| Memory (EM) | 0.05 |
| Processing speed (PS) | −0.17 |
| Model $R^2$ | 0.40 |

*S20. Standardized coefficients from the simultaneous regression of vocabulary (raw scores) on the five factors of the raw-score EF-referenced bifactor-(S-1) model, showing the factors that predicted vocabulary. $N = 2,155$. g, LS and PS: $p < .001$; SF and EM: not reliably different from zero. These latent regression coefficients differ from the zero-order and partial factor-score correlations in Supplementary Figure S1.*

#### Supplementary interpretation notes

The expanded-battery analyses yielded standardized residualized specific loadings of PS = 0.80–0.82, LS = 0.84–0.86, EM = 0.67–0.68, and SF = 0.74–0.75. The LS–EM correlation increased from 0.23 in the core model to 0.36 in the expanded model, plausibly reflecting denser sampling of narrative recall and encoding-retrieval tasks. Expanded model fit was weaker than in the full sample (residualized RMSEA 0.059 versus 0.041); these results support architectural similarity with qualifications, not identical fit.

In the symmetrical bifactor sensitivity analysis with EF as an independent factor, allowing correlations among five specific factors produced an improper solution. Constraining the specific factors to orthogonality produced a worse-fitting model (residualized CFI = 0.982; RMSEA = 0.052; ΔBIC = +49) relative to the EF-reference full model. The improper solution cannot be ranked as superior on its nominal fit statistics. The reference-defined S-1 interpretation was therefore preferred. With orthogonal specific factors, all five specific factors were retained (standardized loadings 0.51–0.73 raw, 0.55–0.70 AEG, and 0.55–0.78 CCM+), and the EF parcels had the highest general-factor loadings in raw and AEG scores (Supplementary Table S17).

Older participants paused proportionally less than younger participants in all four discursive recordings (pause-time proportion $r$ with age = −0.09 to −0.14), whereas articulation rate slowed with age ($r$ = −0.21 to −0.26); speech rate, which combines the two, declined slightly ($r$ = −0.05 to −0.10). Higher vocabulary scores were associated with less pausing ($r$ = −0.32 to −0.37) and were weakly or not associated with articulation rate ($r$ = −0.01 to −0.11). For the pause composite, the age coefficient ($\beta = -0.15$) was reduced to −0.10 with education and to −0.03 ($p = .10$) with vocabulary, which was positively correlated with age ($r = 0.29$). With education, gender, race/ethnicity, and L2 also included, vocabulary ($\beta = -0.32$) and education ($\beta = -0.17$) predicted less pausing, and age did not ($\beta = -0.03$, $p = .09$; Supplementary Tables S18–S19).
